# Treatment Response or Measurement Error? Certified False-Positive Limits for PHQ-9 Responder Criteria

**DOI:** 10.64898/2026.12.27.26371553

**Authors:** Ming-Chih Kao

## Abstract

**Background and objective:** Patient Health Questionnaire-9 (PHQ-9) responder rules count a fixed score reduction as response. The false-positive responder rate is usually reported as one average. We certify false-positive limits for individual patients against the standard alpha of 5%.

**Methods:** We used single-visit responses of 41,714 US adults (National Health and Nutrition Examination Survey, 2005–2023). Treating model choice as a nuisance, we fitted eleven models in R and certified false-positive limits under each: upper bounds on the chance of response without true change, for everyone in the central 99% of adults. We evaluated a stricter definition of responder, *confirmed 5-point drop*: both of two follow-ups at least 5 points below the average of two new baselines.

**Results:** Across eleven models, the certified false-positive limit (central 99%) for the commonly used 5-point drop ranged from 12.3% to 20.7%. The limit fell below 5% in every model (0.67% to 4.2%) with the threshold increased to 10 points. Within the clinical range (expected scores 10 or more), the false-positive rate for a 5-point drop averaged 10.2% to 13.5%. *Confirmed 5-point drop* had a certified limit of 1.7% to 4.9%, and detected 81% to 85% of true falls from 11 to 3 and 36% to 37% of falls from 11 to 6 (versus 56% for a single 5-point drop).

**Discussion and conclusion:** For some patients, 5-point drops occur without change far more than 5% of the time in multiple models, so single-score drop responder analysis may be misleading. In all eleven models, *confirmed 5-point drop* (two baselines, two follow-ups) lowers false positives to 5% or less in the central 99% of adults if severity is steady and scores are otherwise independent. Stable personal answering habits could raise the highest rate to about 6.5%. We created a framework for certifying false-positive limits for responder analysis and suggest that, under these assumptions and at the cost of two more questionnaires and at least four more weeks, false-positive limits can be controlled at the nominal 5% level in clinical trials and clinical settings using the PHQ-9. Clinical validation, logistics and patient burden must be considered.

**What is new?:**

- We certified false-positive limits for PHQ-9 score reductions: upper bounds on the chance of counting a change when nothing has changed, for every person in the central 99% of adults. Across eleven measurement models, the limit was 12.3% to 20.7% for a 5-point drop and 2.6% to 8.6% for an 8-point drop.
- A 10-point drop was the smallest single drop with a limit within 5% in all eleven models and across severity levels (0.67% to 4.2%). From an observed score of 11, it requires a follow-up score of 1 or less, so requiring a larger single drop protects alpha at the cost of statistical power.
- At expected scores of 10 or more, average false-positive rates for a 5-point drop were 10.2% to 13.5% across the models, compared with limits up to 20.7% for patients at some severity levels. In general, the false-positive rate of responder analysis varies across severity levels, and the average does not hold for each patient.
- With steady severity and otherwise independent scores, across eleven models, a *confirmed 5-point drop* (two follow-up scores at least 5 points below the average of two new baselines) averaged 1.1% to 2.1% false positives at expected scores of 10 or more (certified limit 1.7% to 4.9%). Stable personal answering habits, which single-visit data cannot detect, could raise this limit above 5% (highest rate found, about 6.5%). The confirmed drop detected 81% to 85% of true expected-score falls from 11 to 3, but only 36% to 37% from 11 to 6.
- For one patient, in a comparison planned before the baseline is taken, use the false-positive limit, not a group average. For the responder proportion of a single group, use the average for the people enrolled.

## 1 Introduction

Clinicians and trialists use the Patient Health Questionnaire-9 (PHQ-9) [1], a nine-item depression questionnaire scored 0 to 27, to track treatment response [2, 3]. Responder rules differ. Some count a score reduction of 5 points [4], described in one study as true change “with 95% certainty” [5] (Supplementary Section S6); another requires 6 points [6]. Quality measures [7] use a 50% reduction or a score below 5 [2]. Counting a response when nothing has changed can keep patients on ineffective treatment or, without a control group, credit an intervention with a benefit that never occurred.

Measurement error on the PHQ-9 is usually summarized as one number for every patient, such as a reliable change index [8] or minimal detectable change [9]; one published value [10] implies a 3.0% chance of a 5-point drop without change (Supplementary Section S6). In item response theory (IRT), however, measurement error varies with severity [11, 12], and so does the false-positive rate of a reliable change index [13, 14]. Earlier work has noted that values estimated for a population need not hold for each person [10].

Exact item response methods exist for single-score intervals [15–17] and, in Rasch-family models, for one person’s change given the total across both visits [18–20]. The graded response model lacks this sufficient total. For any item response model, an established recursion gives a person’s exact score distribution [21] and has been used to find how consistently one score classifies that person [22]. We apply this recursion to score differences and, as done for passing scores [23], bound the false-positive rate over people under each fitted model.

Repeating a measurement is known to reduce error, including in responder proportions [24], and other fields have measured how much: in glaucoma, confirming apparent progression with a repeat test lowered the estimated false-positive rate from 15.7% to 4.5% per patient every 3 months [25]. In depression, a task force advised meeting response criteria for 3 consecutive weeks, partly because of measurement error [26]. We quantify what each added PHQ-9 buys, on average and for the least favorable person, and what it costs in questionnaires, weeks, and missed improvement.

We address measurement error, not how much change matters to patients. We use 5% as the reference.

## 2 Methods

### 2.1 Data

We analyzed eight cycles of the National Health and Nutrition Examination Survey (NHANES), 2005–2006 through 2017–2018 plus 2021–2023 [27, 28]. Of 46,833 adults with a PHQ-9 record, 41,714 answered all nine items (Supplementary Section S1). Survey weights represent US civilian noninstitutionalized adults, among whom 8.3% scored 10 or more.

### 2.2 Eleven models of how people answer

We do not know which statistical model is right, so we treated the choice of model as a nuisance: an unknown that must not break a rule. We fitted eleven models to the nine PHQ-9 items, all with the R package mirt [29]; for seven we supplied the item formulas (Figure 1; Supplementary Section S2).

**Figure 1:**
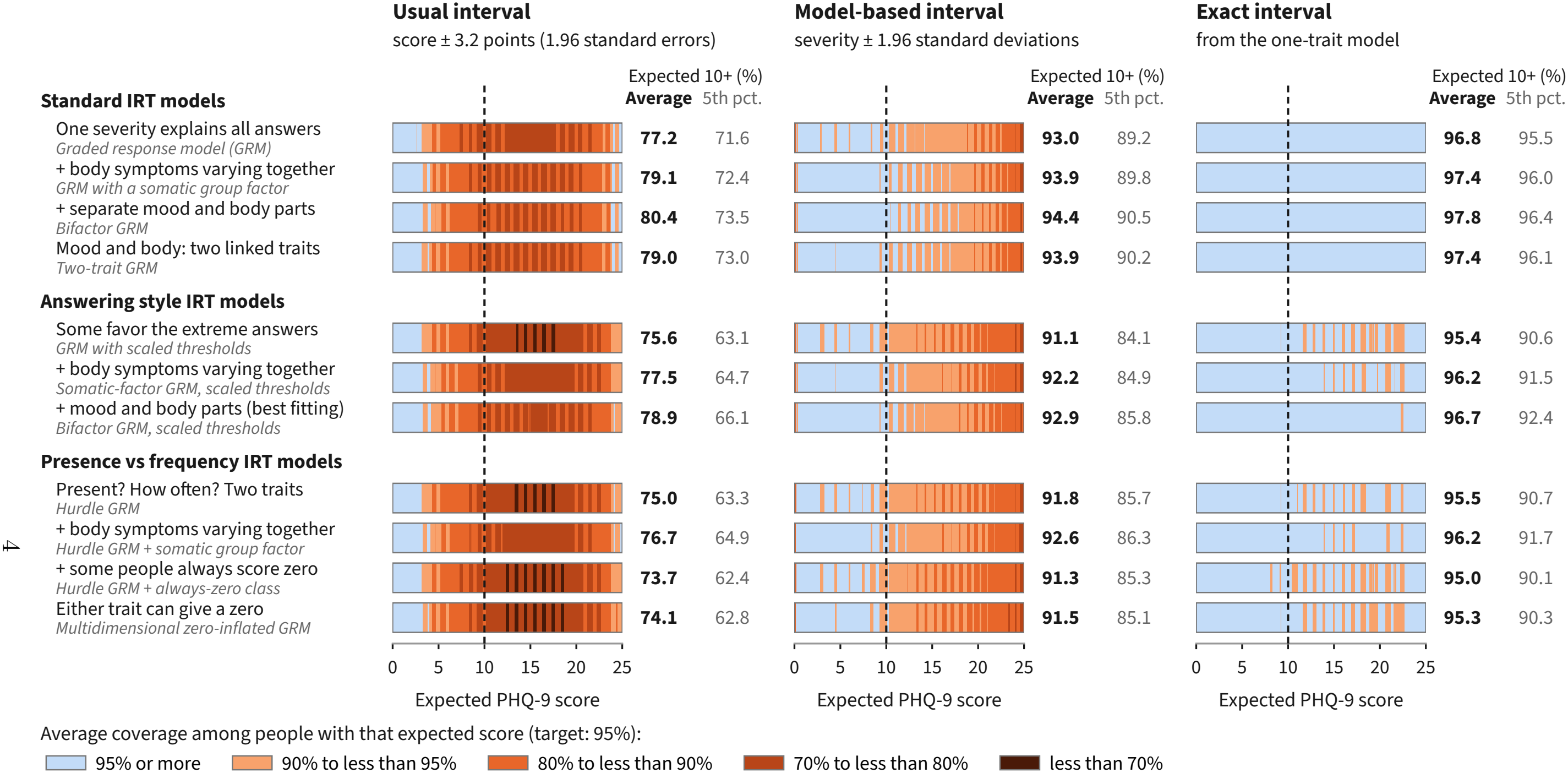
The usual and model-based 95% confidence intervals provide varying and often inadequate coverage across severity levels. Usual interval: the score *±* 1.96 standard errors of measurement from Cronbach’s alpha, which is *±*3.2 points at every score (cut off at 0 and 27). Model-based interval: estimated severity *±* 1.96 standard deviations under the one-trait model, converted to the PHQ-9 scale. At expected scores of 10 or more they contained a person’s expected score 73.7% to 80.4% and 91.1% to 94.4% of the time on average, depending on the model. Exact interval: all severities at which, under the one-trait model, a score at least this high and a score at least this low each have a chance of 2.5% or more; it averaged at least 95% there in every model, but not at every score: it is sure to reach 95% for each person only under the one-trait model (top row), and under the seven models of the two lower groups even its average falls below 95% at some expected scores (orange). PHQ-9: nine-item depression questionnaire, 0 to 27 (higher is worse); expected score: a person’s average over many repetitions. The eleven models were fitted to single visits of 41,714 US adults (National Health and Nutrition Examination Survey, 2005–2023). *What was calculated*. From each model, 2,097,152 people were drawn. For each person, the probability of every score from 0 to 27 was calculated exactly from the item formulas. The person’s coverage is the total probability of the scores whose 95% interval contains that person’s expected score. Each kind has 28 intervals, one for each score. *Rows*. “+” adds to the first model of the group; best fitting: of the eleven, best predicted answers left out of the fit. IRT: item response theory, which gives the chance of each answer from a person’s traits. Standard: everyone uses the four answers alike; body symptoms are sleep, energy, appetite and movement. Answering style: equally depressed people can use the four answers differently, some favoring the extreme ones. Presence vs frequency: one trait decides whether a symptom is there, another how often. *Colors and numbers*. Color: average coverage of people with that expected score, in steps of 0.1 point up to 25, above which there are few people; stripes appear because scores are whole numbers, so coverage jumps where the expected score crosses the end of an interval. Dashed line: expected score 10. Numbers, rounded down: people with expected scores of 10 or more; 95% of them have a coverage of at least the 5th percentile (pct.).

Given a person’s traits, the nine answers are independent. Four are *standard IRT models*, in which everyone uses the four answers alike. In the one-trait graded response model [30], one severity drives all nine answers. In the two-trait model there is no overall severity: the four somatic items (sleep, energy, appetite, movement) measure one trait and the five cognitive-affective items another, and the two correlate at 0.88. The one-trait model with a somatic factor keeps one overall severity for all nine items and adds an independent factor that raises or lowers a person’s somatic answers together, beyond what severity predicts. The model with two factors (bifactor) adds a second such factor for the cognitive-affective items.

Three *answering style IRT models* add, to the one-trait model and to each model with factors, a personal tendency to favor or avoid the extreme answers. Four are *presence vs frequency IRT models*. In the hurdle model [31, 32], one trait governs whether a symptom is present and a second, correlated trait how often it occurs if present; two versions add a group that always scores 0 (15.2% of adults) or a somatic factor. In the zero-inflated model [33], a person who can have a symptom may still answer 0.

The model with an answering style and both factors best predicted answers in survey cycles left out of the fit; we call it best fitting. We show two models in detail: the one-trait model, the simplest, and the hurdle model with an always-zero group, the easiest to interpret of those with higher limits.

### 2.3 False-positive rate, average and limit

Expected score is the PHQ-9 score a person averages over many repeated administrations. “Nothing has changed” means traits stay the same at both visits and the two answer sets are otherwise independent. The false-positive rate of a *c*-point drop, a score reduction of at least *c* points from the first visit to the second, is its chance for a person in whom nothing changes.

The average false-positive rate averages over people with a given expected score, or expected scores of 10 or more (6.5% to 7.0% of adults, depending on the model). The false-positive limit is the largest false-positive rate over the central 99% of adults: everyone except the 1% with the most unusual traits (in the hurdle model, among adults outside the always-zero group). “Certified” here means a mathematically proven upper bound under a stated model, calculated by computer; it was not checked in a proof assistant.

Applying these rates to one person assumes that a model of cross-person score variation also describes within-person variation on repetition, which one visit cannot test [34, 35]. Single-visit estimates have been used for the PHQ-9’s minimal detectable change [9] and for change on the Beck Depression Inventory-II [36]. McAleavey, however, accepts only reliability from repeated administrations for the reliable change index [10]. We calculated how stable answer habits would change the false-positive rates (Supplementary Section S7).

We calculated how often three 95% intervals contain a person’s expected score (coverage): the usual interval, the score ± 1.96 standard errors of measurement from Cronbach’s alpha (±3.2 points at every score); the model-based interval, estimated severity ± 1.96 standard deviations; and the exact interval [15]. The last two use the one-trait model (Supplementary Section S6).

### 2.4 Repeating the questionnaire

Averaging several baselines [37] and asking that improvement last [26] are established advice; we aim to quantify the benefits of this practice. At a fixed 5-point drop, we compared five plans with new baselines not used for entry: one baseline with one follow-up or two follow-ups both required to show the drop; and two averaged baselines with one follow-up, two averaged follow-ups, or two follow-ups both required to show the drop (the *confirmed 5-point drop*). We evaluated the first and last plans for a drop of at least 50%. Under all eleven models, we calculated average false-positive rates and certified limits at expected scores of 10 or more, and the chance of detecting true expected-score falls from 11 to 3, 11 to 6 and 20 to 10 with answering style fixed. Because the PHQ-9 covers the past two weeks, each second baseline or follow-up adds at least two weeks.

### 2.5 Enrollment and minimal detectable change

Studies often enroll people scoring 10 or more and reuse that score as baseline, causing later scores to drop with nothing changed through regression to the mean [37–39]. Among enrolled adults, we averaged false-positive rates with the entry score reused and with a fresh baseline, for single drops and a drop of at least 50% (Supplementary Section S5); for the confirmed 5-point drop we searched for the highest rate.

We calculated minimal detectable change (MDC95) by expected score from one person’s repeated-score variance, alongside the usual Cronbach’s alpha formula (Supplementary Section S6).

### 2.6 Computation

We drew people from each fitted model (2,097,152 for the intervals) and calculated each person’s probability of every score exactly from the item formulas [21], without simulating answers. For the certified limits, our own software bounded the false-positive rate over whole regions of people. A second, separately written program recomputed the averages and found no person whose false-positive rate exceeded a limit (Supplementary Section S9). Reporting followed applicable STROBE [40] items. The study was not registered.

## 3 Results

The error of a PHQ-9 score depends on severity and on how people answer (Figure 1). Averaged over all adults, the usual interval (±3.2 points) contained the expected score 94.2% to 95.4% of the time across eleven models; at expected scores of 10 or more, only 73.7% to 80.4%. Model-based intervals averaged 91.1% to 94.4% there, and exact intervals at least 95% in every model. Therefore, no fixed score reduction has one false-positive rate for every patient.

### 3.1 The certified false-positive limit was 12.3%–20.7% for a 5-point drop; only drops of 10 points or more stayed within 5% in every model

In all eleven models, the false-positive limit of a 5-point drop between two visits was above 5%: 12.3% to 20.7% (Table 1). It was 2.6% to 8.6% for an 8-point drop and 0.67% to 4.2% for a 10-point drop. Seven points were enough in the four standard models; each of the other seven needed ten. Conclusions held when all eleven models were refitted to interview answers or with adjusted weights, when nine were fitted to self-administered answers (two, including the best-fitting, only with slopes and loadings capped), or when each trait was kept within its own central 99%: the false-positive limit stayed above 5% for a 5-point drop and within 5% for a 10-point and a confirmed 5-point drop at expected scores of 10 or more (Supplementary Table S5).

**Table 1:** Certified false-positive limits (%) of a single PHQ-9 drop between two visits under eleven measurement models, for smallest drops counted of 5 to 12 points (columns).

| Model | 5 | 6 | 7 | 8 | 9 | 10 | 11 | 12 | Within 5% |
|---|---|---|---|---|---|---|---|---|---|
| One trait* | **12.8** | **8.2** | 5.0 | 2.9 | 1.6 | 0.76 | 0.36 | 0.16 | 7 |
| Two traits, somatic and cognitive-affective | **12.3** | **7.8** | 4.7 | 2.6 | 1.4 | 0.67 | 0.31 | 0.13 | 7 |
| One trait, somatic factor | **12.6** | **8.1** | 4.9 | 2.8 | 1.5 | 0.73 | 0.34 | 0.15 | 7 |
| One trait, somatic and cognitive-affective factors | **12.5** | **7.9** | 4.8 | 2.7 | 1.5 | 0.73 | 0.36 | 0.19 | 7 |
| One trait, answering style | **19.5** | **14.6** | **10.6** | **7.5** | **5.1** | 3.3 | 2.1 | 1.3 | 10 |
| One trait, answering style, somatic factor | **19.9** | **15.1** | **11.0** | **7.9** | **5.4** | 3.6 | 2.4 | 1.5 | 10 |
| One trait, answering style, somatic and cognitive-affective factors<sup>b</sup> | **20.7** | **15.9** | **11.8** | **8.6** | **6.1** | 4.2 | 2.8 | 1.9 | 10 |
| Hurdle | **19.9** | **15.5** | **10.6** | **7.8** | **5.6** | 3.4 | 2.3 | 1.5 | 10 |
| Hurdle, always-zero group* | **20.1** | **15.8** | **10.8** | **8.1** | **5.8** | 3.5 | 2.4 | 1.6 | 10 |
| Hurdle, somatic factor | **20.4** | **16.4** | **10.9** | **8.3** | **6.2** | 3.6 | 2.6 | 1.8 | 10 |
| Zero-inflated, two traits | **20.2** | **16.3** | **10.6** | **8.1** | **6.1** | 3.4 | 2.5 | 1.7 | 10 |

Calculated from survey-weighted models fitted to single-visit PHQ-9 answers of 41,714 US adults (National Health and Nutrition Examination Survey, NHANES, 2005–2023). PHQ-9 is a nine-item depression questionnaire scored 0 to 27 (higher is worse). The false-positive rate is the chance that the second score is lower than the first by at least the stated number of points when nothing about the person has changed. The certified false-positive limit is a calculated upper bound, rounded up, on that rate for every person in the central 99% of adults, the 99% with the most typical trait values; in the hurdle model with an always-zero group, of adults outside that group. Traits describe how people differ: one trait, overall severity; hurdle and zero-inflated models, whether symptoms are present and how often they occur; answering style, how strongly a person favors the extreme answers; somatic and cognitive-affective factors, which type of symptom predominates. The last column is the smallest drop, in points, whose limit is at most 5%. \*The two models shown in detail. <sup>b</sup>Best fitting of the eleven. Limits above 5% are bold.

This is what one visit pair would need, not a treatment goal: from an observed score of 11, an 8-point drop requires 3 or lower and a 10-point drop 1 or lower.

### 3.2 Averages hid the limit: at expected scores of 10 or more, false-positive rates for 5-point score reductions averaged 10.2%–13.5% across eleven models

Among adults with expected scores of 10 or more a 5-point drop averaged 10.2% to 13.5% false positives across eleven models (Table 2; Supplementary Section S3). In every model, the false-positive rate exceeded 5% for at least 92.8% of these people. Averages varied with expected score (Figure 2), from 4.4%–6.2% at 5 to 11.0%–14.6% at 15. At a given expected score, average false-positive rate and limit nearly agreed in the four standard models but not in the other seven.

**Table 2:** Calculated false-positive rates (%) of PHQ-9 responder rules by expected score under two of the eleven models: the simplest (one-trait), and the hurdle model, the easiest to interpret of those with higher limits.

| Smallest drop | Average rate / false-positive limit (%), by expected PHQ-9 score |  |  |  |  |
| counted (points) | 5 | 10 | 15 | 20 | 10 or more |
|---|---|---|---|---|---|
| *One-trait model* |  |  |  |  |  |
| 4 | **11.5** / **12.5** | **17.1** / **17.5** | **18.8** / **18.8** | **16.6** / **17.1** | **17.8** / **18.8** |
| 5 | **6.2** / **7.0** | **11.1** / **11.5** | **12.7** / **12.8** | **10.6** / **11.0** | **11.7** / **12.8** |
| 6 | 3.1 / 3.6 | **6.7** / **7.1** | **8.1** / **8.2** | **6.3** / **6.7** | **7.3** / **8.2** |
| 7 | 1.4 / 1.7 | 3.8 / 4.1 | 4.9 / 5.0 | 3.5 / 3.8 | 4.3 / 5.0 |
| 8 | 0.58 / 0.74 | 2.1 / 2.2 | 2.8 / 2.9 | 1.8 / 2.1 | 2.4 / 2.9 |
| 9 | 0.22 / 0.30 | 1.0 / 1.2 | 1.5 / 1.6 | 0.90 / 1.0 | 1.2 / 1.6 |
| 10 | 0.08 / 0.11 | 0.48 / 0.53 | 0.76 / 0.76 | 0.40 / 0.47 | 0.61 / 0.76 |
| 11 | 0.03 / 0.04 | 0.21 / 0.24 | 0.36 / 0.36 | 0.17 / 0.20 | 0.28 / 0.36 |
| 12 | 0.01 / 0.02 | 0.08 / 0.10 | 0.16 / 0.16 | 0.06 / 0.08 | 0.12 / 0.16 |
| *Hurdle model* |  |  |  |  |  |
| 4 | **10.6** / **19.5** | **17.9** / **24.8** | **20.6** / **24.8** | **18.5** / **21.5** | **19.4** / **25.1** |
| 5 | **5.8** / **14.8** | **12.0** / **19.9** | **14.6** / **19.8** | **12.6** / **15.9** | **13.5** / **20.1** |
| 6 | 3.0 / **10.7** | **7.7** / **15.6** | **9.9** / **15.3** | **8.1** / **11.4** | **9.0** / **15.8** |
| 7 | 1.4 / **5.8** | 4.7 / **10.5** | **6.4** / **10.4** | 4.9 / **7.3** | **5.7** / **10.8** |
| 8 | 0.67 / 4.1 | 2.8 / **7.8** | 4.0 / **7.7** | 2.9 / 4.8 | 3.5 / **8.1** |
| 9 | 0.30 / 2.6 | 1.6 / **5.6** | 2.4 / **5.5** | 1.6 / 3.1 | 2.0 / **5.8** |
| 10 | 0.12 / 1.2 | 0.85 / 3.3 | 1.4 / 3.3 | 0.82 / 1.7 | 1.1 / 3.5 |
| 11 | 0.05 / 0.71 | 0.45 / 2.3 | 0.75 / 2.3 | 0.42 / 0.98 | 0.60 / 2.4 |
| 12 | 0.02 / 0.38 | 0.22 / 1.5 | 0.39 / 1.5 | 0.20 / 0.55 | 0.31 / 1.6 |

Calculated from survey-weighted models fitted to single-visit PHQ-9 answers of 41,714 US adults (National Health and Nutrition Examination Survey, NHANES, 2005–2023). PHQ-9 is a nine-item depression questionnaire scored 0 to 27 (higher is worse). Expected score is the score a person would average over many repeated administrations; the columns 5, 10, 15 and 20 hold people whose expected score rounds to that number. One-trait model: graded response model in which one severity explains all nine items. Hurdle model: separate traits for whether a symptom is present and how often it occurs if present, plus a group who always scores 0. Each cell reports average false-positive rate / false-positive limit; the false-positive rate is the chance of counting a drop when nothing has changed. The average is over adults at that expected score; the “10 or more” column averages over adults with expected scores of 10 or more. The false-positive limit is a computed upper bound, rounded up, on the largest rate over the central 99% of adults (outside the always-zero group for the hurdle model). Values above 5% are bold.

**Figure 2:**
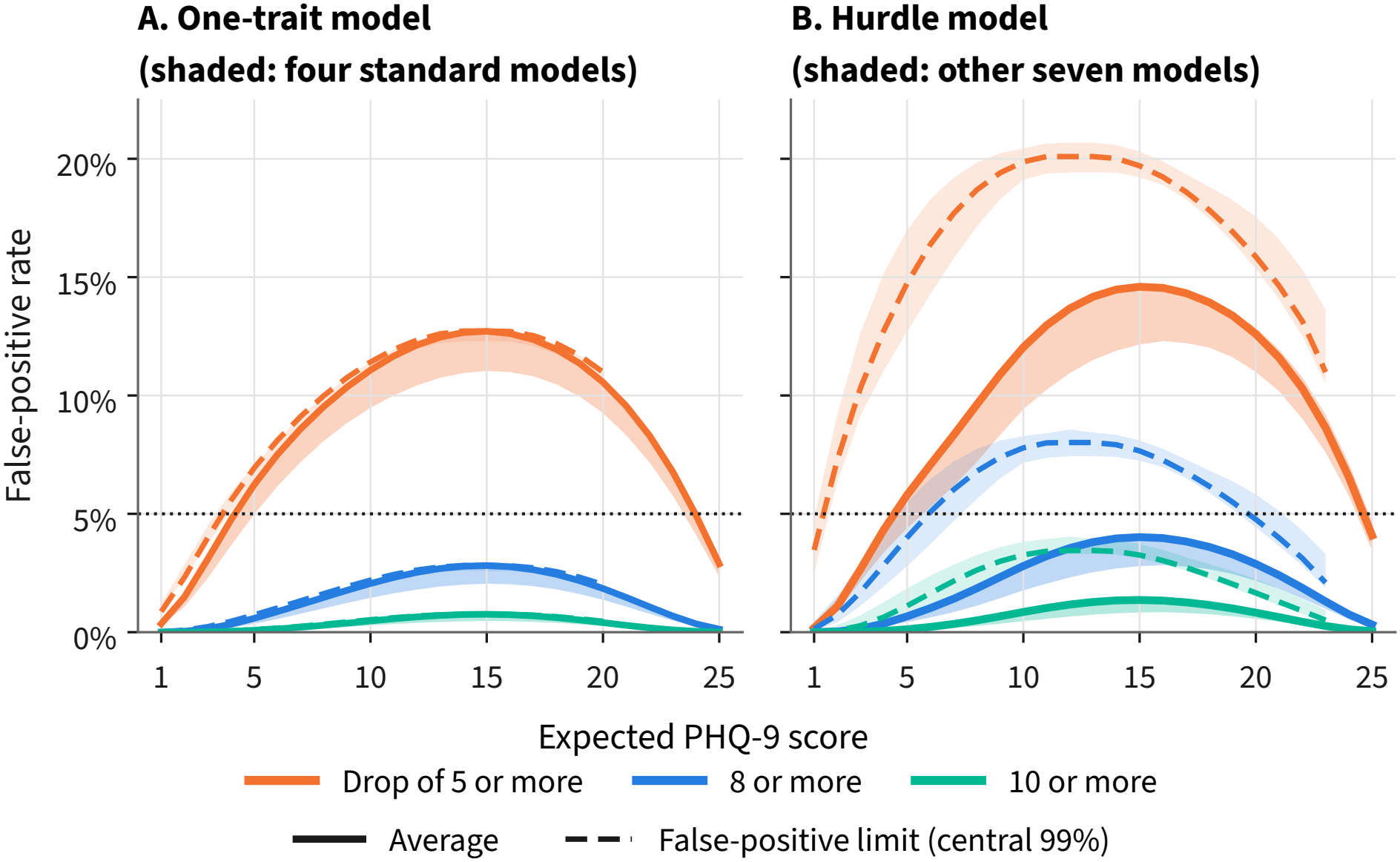
False-positive rates of PHQ-9 responder rules vary strongly with a person’s expected score; the false-positive limit is close to the average in four of eleven models and well above it in the other seven. Rates are calculated from survey-weighted models fitted to single-visit PHQ-9 answers of 41,714 US adults (National Health and Nutrition Examination Survey, NHANES, 2005–2023). PHQ-9 is a nine-item depression questionnaire scored 0 to 27, with higher scores indicating greater severity. Expected score (horizontal axis) is the score a person would average over many repeated administrations, rounded to a whole number. False-positive rate (vertical axis) is the chance that a rule counts a drop when nothing about the person has changed between two visits. Left panel: one-trait graded response model, in which one severity explains all nine items. Right panel: hurdle model, which separates whether a symptom is present from how often it occurs if present, plus a group who always scores 0. Shading behind each line runs from the lowest to the highest value over a group of models that includes the one drawn: on the left, the four standard models, in which everyone uses the answers in the same way; on the right, the seven in which people also differ in whether a symptom is present or in how strongly they favor the extreme answers. Line colors show drops of at least 5, 8, and 10 points. At each expected score, the solid line is the average rate over people with that score, and the dashed line is the false-positive limit: an upper bound on the largest rate among people with that score who belong to the central 99% of adults, the 99% with the most typical traits (outside the always-zero group in the hurdle model). An observed score does not give a person’s expected score, so use the limit over all expected scores in the central 99% (5-point drop: 12.8% on the left, 20.1% on the right). Dashed lines stop at 20 (left) and 23 (right), where the central 99% ends; in the left panel they lie almost on the solid lines. Scores 1 to 25 are shown. Dotted line: 5%.

### 3.3 At a fixed 5-point score reduction threshold, two added questionnaires cut average false-positive rates from 10.2%–13.5% to 1.1%–2.1% and detection of 11-to-6 falls from 56% to 36%–37%

At expected scores of 10 or more (Figure 3; Supplementary Table S4), a second follow-up that must also show the drop lowered the false-positive limit from 12.3%–20.7% to 4.5%–9.4%, and detection of 11-to-6 falls from 56% to 41%–42%. A second baseline, averaged with the first, lowered the false-positive limit less (7.9%–16.0%) and left detection nearly unchanged. With two baselines and two follow-ups, requiring only that the follow-up average be at least 5 points below the baseline average kept detection of those falls at 54%–55%, but its false-positive limit was 4.2%–11.0%, above 5% in seven of eleven models. Of the 5-point plans, only the *confirmed 5-point drop* responder definition had a false-positive limit within 5% in every model (1.7%–4.9%). It detected 81%–85% of 11-to-3 falls but only 36%–37% of 11-to-6 falls. Confirming a 50% drop credited a true fall from 20 to 10 only 29%–30% of the time, against 86%–92% for the confirmed 5-point drop.

**Figure 3:**
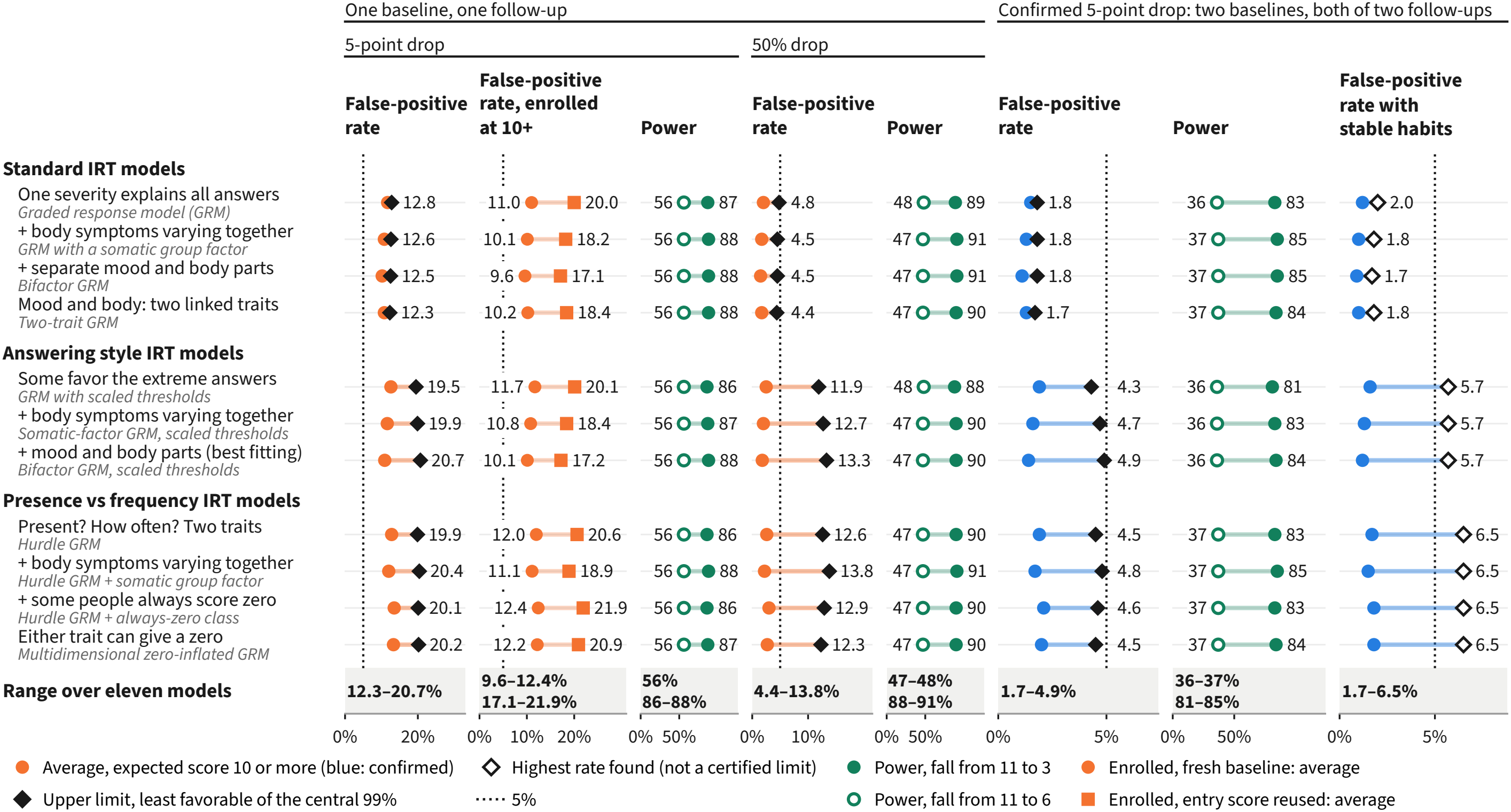
In each of eleven models of how people answer the PHQ-9, one 5-point drop gives more than 5% false positives on average among people with expected scores of 10 or more, while the upper limit for a confirmed 5-point drop is at most 4.9% if people have no stable habits in answering particular items. PHQ-9: nine-item depression questionnaire, 0 to 27 (higher is worse); expected score: a person’s average over many repetitions. Models were fitted to single visits of 41,714 US adults (National Health and Nutrition Examination Survey, 2005–2023). Rates were calculated from each person’s exact score probabilities, without simulating answers. *Rows*. “+” adds to the first model of the group; best fitting: of the eleven, best predicted answers left out of the fit. IRT: item response theory, which gives the chance of each answer from a person’s traits. Standard: everyone uses the four answers alike [30]; body symptoms (sleep, energy, appetite, movement) may vary together [41, 42], or mood and body may be two traits [43], here linked. Answering style: equally depressed people can use the four answers differently, some favoring the extreme answers and others the middle ones [44]; the “+” rows are our extensions. Presence vs frequency: one trait decides whether a symptom is there, another how often [31–33]; some adults may always score 0 [45]. *Columns*. False positive: the drop is counted although nothing about the person has changed; severity is steady and repeated scores differ only by chance, independently. 5-point drop: the follow-up score is at least 5 points below baseline; 50% drop: at most half of a baseline above 0; confirmed: each of two follow-up scores is at least 5 points below the average of two baselines. Black diamonds, with their values: the upper limit for the least favorable person among the central 99% of adults (all but the 1% with the most unusual traits), a certified upper bound. Limits for 5-point drops cover every expected score within the central 99%; those for a 50% drop cover only expected scores of 10 or more. Enrolled at 10+: averages among unchanged adults who scored 10 or more at entry, with a fresh (new) baseline or the entry score reused as baseline. Power: average chance of counting a true fall in expected score from 11 to 3 or to 6. A fall from 20 to 10 is exactly half, so the 50% drop counts it only 54%–55% of the time, against 91%–94% for the 5-point drop. Stable habits: leaning toward the same answers to particular items at every visit. Habits made up 10%, 25% or 50% of the chance variation in each answer; the average (circle; people whose expected score, averaged over habits, is 10 or more) and the highest rate found (open diamond) are each the largest over these shares and can come from different ones. Dotted lines: 5%. Last row: range of the printed values.

The confirmed 5-point drop’s false-positive limits were the same at any expected score in the central 99% of adults (Figure 3); in the central 99.9%, they stayed within 5% in ten models, but one person under the best-fitting of the eleven reached 5.2% (Supplementary Section S4). When stable personal answering habits made up 10%, 25% or 50% of each answer’s chance variation, average false-positive rates fell in all eleven models, but the highest false-positive rate found for the confirmed 5-point drop rose to 5.5% to 6.5% in the seven answering style and presence vs frequency models (at most 2.0% in the standard four; found by search, not certified; Supplementary Table S8). Using the entry score as one of the two baselines raised the confirmed 5-point drop’s largest false-positive rate found to 4.2% to 4.7% in the four standard models and 10.1% to 15.7% in the other seven, among people with at least a 10% chance of scoring 10 or more.

### 3.4 Reusing the entry score raised 5-point false-positive rate averages from 9.6%–12.4% to 17.1%–21.9%

These averages are over enrolled, unchanged adults (Supplementary Table S7). For people who rarely score 10 or more, the reused-baseline false-positive rate approaches 100% (Supplementary Section S5). Among unchanged adults enrolled at a score of 10 or more, a drop of at least 50% averaged 2.9% to 4.9% false positives across eleven models with a fresh baseline and 7.2% to 10.2% when the entry score was reused. With a fresh baseline, the false-positive limit was 10.7% to 26.2% among adults with at least a 10% chance of enrolling, because half of a low baseline is only a few points.

### 3.5 Minimal detectable change was 3.6–3.9 points at expected score 2 and 7.2–8.4 at 15 across eleven models

MDC95 rose with expected score in all eleven models (Figure 4); at 10 it was 6.8–7.6 points. The usual Cronbach’s alpha formula gave 4.6 points.

**Figure 4:**
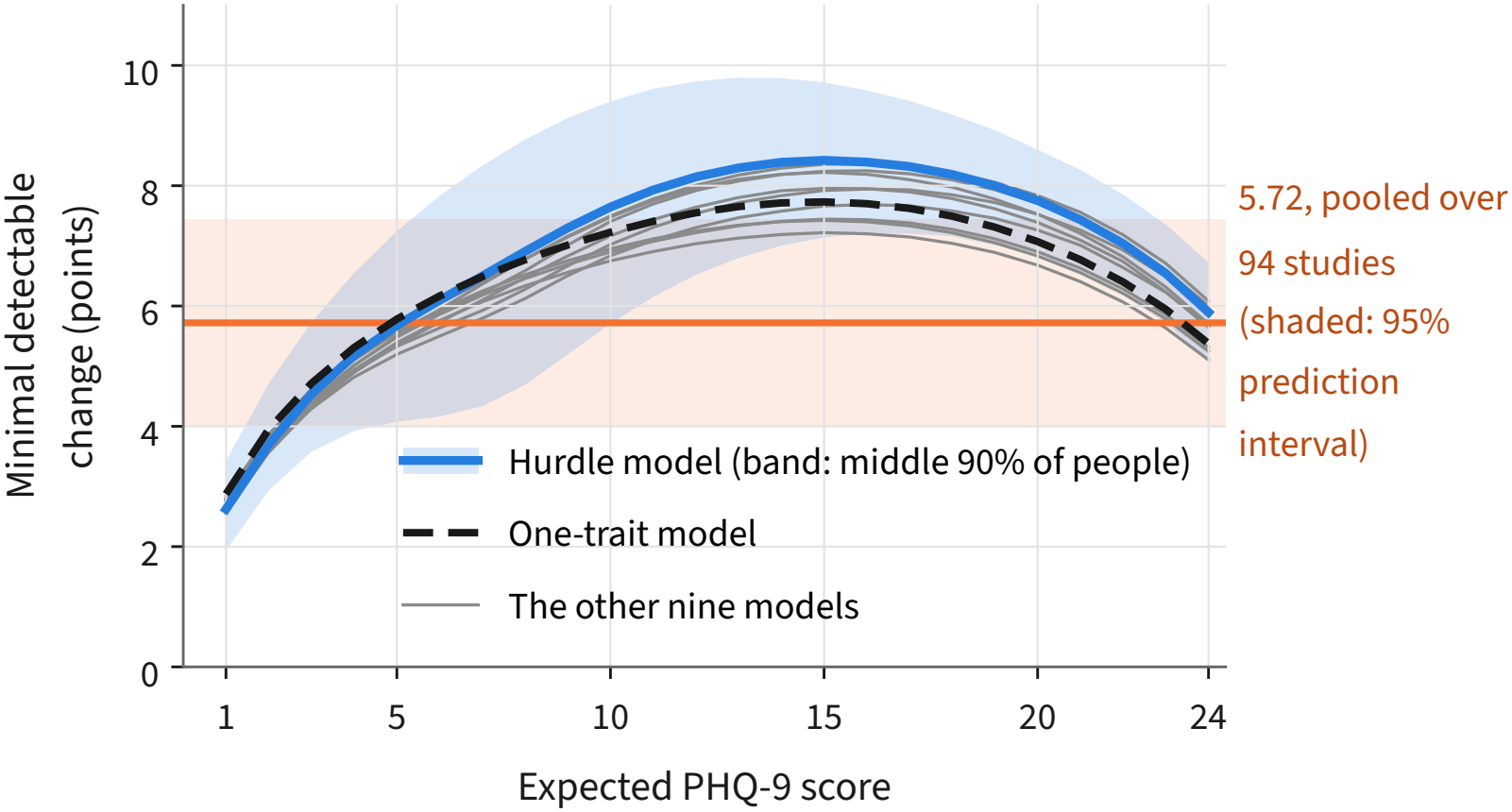
Minimal detectable change (MDC95) on the PHQ-9 depends on the expected score: it is smallest at low scores, largest near 15, and above a pooled single value over the middle of the range. Values are calculated from survey-weighted models fitted to single-visit PHQ-9 answers of 41,714 US adults (National Health and Nutrition Examination Survey, NHANES, 2005–2023). PHQ-9 is a nine-item depression questionnaire scored 0 to 27 (higher is worse). Expected score (horizontal axis) is the score a person would average over many repeated administrations. MDC95 (vertical axis, points) is the conventional threshold for a change beyond measurement error (nominally 95% confidence, assuming normal errors), computed from the variance of one person’s repeated scores at each expected score. Blue solid line: hurdle model (separate traits for whether a symptom is present and how often it occurs if present, plus an always-zero group), calculated from the average variance of people at each expected score. Blue shaded band: middle 90% of people at that expected score under the hurdle model. Black dashed line: one-trait graded response model, in which one severity explains all nine items. Thin gray lines: the other nine models fitted to the same answers. Orange horizontal line: pooled MDC95 of 5.72 points from a meta-analysis of 94 studies using single-administration Cronbach’s alpha [9]; orange shading shows its 95% prediction interval, the range expected in a new study. Expected scores 1 to 24 are shown. The same value applies to a rise or a fall.

## 4 Discussion

In multiple models, a 5-point PHQ-9 score reduction between two visits can occur without change, in more than one in ten visit pairs for some patients. One 5-point drop is therefore not enough evidence of change.

Clinicians see an observed, not an expected, score, so they cannot look up a false-positive rate in our tables. For one patient, use the false-positive limit. It holds for a comparison planned before the baseline is seen; after an unusually high baseline, a chance drop is more likely (Supplementary Section S5). For a group’s responder proportion, the relevant false-positive rate is the average for the people enrolled, with a fresh baseline, as US Food and Drug Administration draft guidance advises [46]. In a randomized trial, false positives raise the responder proportion in both arms and, if sensitivity and specificity are equal across arms, shrink the difference between them [47]; otherwise measurement error can enlarge it [24, 48]. A fresh baseline removes regression to the mean if it is independent of the entry score given the person’s severity [49], which is less likely when the two are taken close together; a correlation of 0.5 with the first new baseline could raise the confirmed 5-point drop’s highest false-positive rate to 8.2% (Supplementary Section S5).

The choice among plans depends on which error matters more and how long one can wait. New baselines two and four weeks after entry would delay treatment by about four weeks, unacceptable when treatment should not wait.

Wang et al. [9] pooled 94 studies and estimated a PHQ-9 MDC95 of 5.72 points (95% prediction interval 4.00 to 7.44) from single-administration Cronbach’s alpha (pooled 0.84). MDC95 is two-sided, nominally allowing 2.5% each for a chance fall and a chance rise; we allow 5% for a fall alone. Theirs rose with the share of people with major depression, and given baseline severity they suggested 7 points; our values by score agree in direction. An MDC that varies with the starting score is also known from Rasch models of two arm-function scales, whose authors judged one fixed value adequate [50].

### 4.1 Limitations

All rates come from models fitted to single-visit answers. Independence between visits, stable traits, and treating cross-person variation as within-person variation are untested assumptions. Stable item-by-item habits, besides raising the confirmed 5-point drop’s highest false-positive rate (Supplementary Section S7), could mimic the patterns behind the answering style and presence vs frequency models, so the need for 10 points, which rests only on them, is less certain than the finding that 5 points are not enough, which the standard models show alone. The exact interval assumes the one-trait model: under the seven non-standard models, its coverage fell below 95% at some scores and for some people. The largest false-positive limit covers these eleven models, not every possible one. Item values were treated as known, and the sampling error of the limits was not calculated. Because this general-population sample includes few severely depressed adults, clinical samples may differ.

### 4.2 Conclusion

Across eleven models fitted to single-visit US adult answers, certified false-positive limits for a 5-point PHQ-9 drop were 12.3% to 20.7%, so a 5-point drop between two visits is not enough evidence of change. To keep the false-positive limit within 5% in every model, a single visit pair would need a 10-point drop, which would miss much real improvement. In all eleven models, requiring a confirmed 5-point drop (two baselines, two follow-ups) lowers false positives to 5% or less in the central 99% of adults while maintaining the 5-point threshold, under the null of unchanged severity and if scores are otherwise independent. Both baselines must be new, and both follow-ups must show the drop. Stable personal answering habits, which single-visit data cannot detect, could raise the highest false-positive rate to about 6.5%. In this work we created a framework for certifying false-positive limits for responder analysis and suggest that, under these assumptions and at the cost of two more questionnaires and at least four more weeks, false-positive limits can be controlled at the nominal 5% level in clinical trials and clinical settings using the PHQ-9. *Confirmed 5-point drop* needs testing on repeated scores in stable patients and validation in clinical populations; logistics and patient burden must be considered.

## Data Availability

The NHANES 2005-2023 data files used (Depression Screener and Demographic files) are publicly available from the National Center for Health Statistics (https://wwwn.cdc.gov/nchs/nhanes/). The computational outputs, including the tables of rates by expected score, are in the public repository with the analysis code (https://github.com/measured-research/phq9-false-positive-rates).

## Declaration of generative AI and AI-assisted technologies in the manuscript preparation process

Generative AI tools, including Claude (Anthropic), Gemini (Google), and Codex and ChatGPT (OpenAI), were used under the author’s direction for statistical method development, computational implementation, verification, and manuscript preparation. The false-positive rates and limits by expected score were cross-checked using separately written programs. The author reviewed and verified the analyses and manuscript and takes full responsibility for the content.

## Data availability

The NHANES 2005–2023 data files are publicly available from the National Center for Health Statistics. The computational outputs, including the tables of rates by expected score, are in the public repository with the analysis code (https://github.com/measured-research/phq9-false-positive-rates).

## Code availability

All models were fitted with the R package mirt. The analysis code (MIT License) and result files (CC BY 4.0) are available at https://github.com/measured-research/phq9-false-positive-rates. The certified false-positive limits were calculated with the author’s own software, which is separate and is available to reviewers on request. With a program in the repository, readers can verify the limits of the 5-, 8- and 10-point drops and of the confirmed 5-point drop under all eleven models.

## Ethics statement

This secondary analysis of publicly available, de-identified NHANES data did not require institutional review board review; NHANES protocols were approved by the NCHS Research Ethics Review Board.

## CRediT authorship contribution statement

Ming-Chih Kao: Conceptualization, Methodology, Software, Formal analysis, Writing – original draft, Writing – review and editing.

