## Supplementary Material for "Treatment Response or Measurement Error? Certified False-Positive Limits for PHQ-9 Responder Criteria"

### Supplementary Appendix

#### S1 Data and sample

We used the Depression Screener and Demographic files of NHANES for 2005–2006 through 2017–2018 and 2021–2023. The 2017–March 2020 release was left out because it repeats the 2017–2018 participants. Of 50,296 adults interviewed, 46,833 were examined and have a PHQ-9 record, and 41,714 of these answered all nine items and were used to fit the models (Table S1). Each was weighted by the examination weight divided by eight and rescaled to sum to the sample size. The main weights were not adjusted for missing answers. Excluded adults were more often women (57.2% versus 51.3% among complete cases) and less often non-Hispanic White (33.6% versus 44.3%). In 2021–2023 self-administration replaced interviews and participation in the examination fell to 77.7%, from 94.5% to 97.4% across 2005–2018, so mode and period cannot be separated.

Table S1: Characteristics of the 41,714 adults with complete PHQ-9 responses (calibration sample): unweighted counts and percentages, and percentages weighted by the examination weight (divided by eight).

| Characteristic | Level | $n$ | % | Weighted % |
| --- | --- | ---: | ---: | ---: |
| Age, years | 18 to 39 | 15,167 | 36.4 | 38.3 |
| | 40 to 59 | 12,577 | 30.2 | 35.7 |
| | 60 or older | 13,970 | 33.5 | 26.0 |
| Sex | Male | 20,299 | 48.7 | 48.9 |
| | Female | 21,415 | 51.3 | 51.1 |
| Race and Hispanic origin | Non-Hispanic White | 18,494 | 44.3 | 66.8 |
| | Non-Hispanic Black | 8,561 | 20.5 | 11.1 |
| | Mexican American | 6,244 | 15.0 | 8.4 |
| | Other Hispanic | 3,957 | 9.5 | 5.9 |
| | Other or multiracial | 4,458 | 10.7 | 7.8 |
| Survey cycle | 2005–06 | 4,799 | 11.5 | 11.7 |
| | 2007–08 | 5,415 | 13.0 | 11.9 |
| | 2009–10 | 5,546 | 13.3 | 11.7 |
| | 2011–12 | 4,925 | 11.8 | 12.3 |
| | 2013–14 | 5,372 | 12.9 | 12.9 |
| | 2015–16 | 5,134 | 12.3 | 12.9 |
| | 2017–18 | 5,068 | 12.1 | 13.7 |
| | 2021–23 | 5,455 | 13.1 | 12.9 |
| Interview language | English | 32,624 | 78.2 | 82.8 |
| | Spanish | 3,635 | 8.7 | 4.3 |
| | Not recorded (2021-23) | 5,455 | 13.1 | 12.9 |

Interview language was not released for 2021–2023.

#### S2 The models

Table S2 gives the eleven models, their sources, and their fit. They form three groups. In the standard IRT models, everyone uses the four answers alike, and people can differ beyond overall severity only in the type of symptom. In the answering style IRT models, people also differ in how strongly they favor the extreme answers. In the presence vs frequency IRT models, whether a symptom is present and how often it occurs depend on two different traits. None is offered as a new model of depression. The model with one trait and an answering style, in which some people favor the extreme answers, is the scaled threshold model as published, with the middle threshold fixed; it is a single model and is listed once. Given a person's traits, the nine answers are independent. The PHQ-9 score is their sum $S$. All traits, styles and factors are normal with mean 0 and variance 1 among US adults. Factors are independent of each other and of everything else; the two traits of a model, or severity and style, may be correlated. The two-trait model is a special case of the bifactor model: if the two traits have correlation $r > 0$, each can be written as $\sqrt{r}$ times one overall severity plus $\sqrt{1-r}$ times an independent factor, so an item with slope $a$ has general loading $a\sqrt{r}$ and group loading $a\sqrt{1-r}$. The ratio of the two is then the same for all items of a group; the bifactor model leaves it free for each item. In the two models with both factors, the movement item loads on the somatic factor in the opposite direction from sleep, energy and appetite. In the hurdle model shown in detail, the two traits have correlation 0.67, and 15.2% of adults always score 0.

We compared the models by how well they predicted answers in survey cycles left out of the fit; each of the eight cycles was left out in turn, and the models were refitted with `mirt`. The best-fitting of the eleven is the one that predicted best, and every model predicted better than the one-trait model. Only the three answering style models leave a choice of which threshold to hold fixed. Their versions with the first threshold fixed, instead of the middle one, have the same number of fitted values and a weighted log-likelihood 118 to 149 higher; these fits come from a separately written Python program. With the first threshold fixed, the certified limit of the confirmed 5-point drop (central 99%, expected scores of 10 or more) was 4.2% for one trait and an answering style, 4.6% with a somatic factor added, and 4.9% with somatic and cognitive-affective factors added, against 4.3%, 4.7% and 4.9% with the middle one fixed. A model with one trait and an answering style predicted about as well as a hurdle model. These data therefore do not show that presence and frequency are separate parts of depression, and a good fit does not show that any extra factor is a real attribute of people.

### S3 Results by model, sample and expected score

Table S3 gives the averages, the limits of the 8-point drop and the limits of the confirmed 5-point drop under each model, and Table S4 those of the other plans, with the power of every plan. Table S5 repeats the limits with other fits and other ranges of people. The interview cycles are 2005–2018 and the self-administered cycle is 2021–2023; in each of the nine models with a limit in both, limits were lower in the self-administered cycle. In the first six rows of the table, the largest 5-point rate found was at least 10.9% in every model with a limit. Every model was refitted in each sample. In the smaller self-administered sample (5,455 adults), two of the eleven models, the two with one trait and both a somatic and a cognitive-affective factor, with (the best-fitting model) and without (the bifactor model) an answering style, appeared to have no finite maximum-likelihood estimate: one item's loading kept growing as the likelihood rose. No limit is given for these fits. With slopes capped at 3 and loadings at $-2$ and 2, both models have a limit; for the confirmed 5-point drop it was 1.4% without and 4.4% with an answering style, and doubling these caps lowered each by about 0.1 percentage point. The highest limit of the confirmed 5-point drop in any refit was 4.95% (best-fitting model, interview). The adjusted weights account for missing answers within cycle, sex, age group, and race and ethnicity. The main central 99% keeps the most typical combinations of traits; under the one-trait model it ends near an expected score of 20. The last two rows use other ranges: each trait within its own central 99%, and people with an expected score of 20 or more.

Table S6 gives the rates at every expected score under the two models shown in detail. The limit describes the least favorable person; among people with an expected score of 10 or more, 95% had

Table S2: The eleven models: chance of an answer of $k$ or higher, source, and fit.

| Model | $C_{ik} = \mathbb{P}(X_i \geq k)$, $k = 1, 2, 3$ | Source, and what differs from it | Values fitted | Gain, left-out (SE) |
|---|---|---|---|---|
| *Standard IRT models* | | | | |
| One trait* | $L(a_i\theta + d_{ik})$ | Graded response model [30], logistic form | 36 | – |
| Two traits, somatic and cognitive-affective | $L(a_i\theta_{(i)} + d_{ik})$, one trait for $G$, one for the other items | Muraki and Carlson [43]; here logistic, one factor per item, factors correlated | 37 | 20.8 (1.6) |
| One trait, somatic factor | $L(a_i\theta + g_i u_1 + d_{ik})$, $g_i = 0$ outside $G$ | Testlet model [41]; here logistic, with free loadings | 40 | 28.5 (2.0) |
| One trait, somatic and cognitive-affective factors | $L(a_i\theta + g_i u_{(i)} + d_{ik})$ | Bifactor model [42], logistic form | 45 | 40.8 (2.3) |
| *Answering style IRT models* | | | | |
| One trait, answering style | $L(a_i\theta + D_{ik})$, $D_{ik} = d_{i2} + (d_{ik} - d_{i2})e^{sv}$ | Scaled threshold model [44]: the middle threshold stays fixed. Style may correlate with severity, as in `MultOrdRS` [51] | 38 | 56.6 (2.7) |
| One trait, answering style, somatic factor | $L(a_i\theta + g_i u_1 + D_{ik})$, $g_i = 0$ outside $G$ | Our extension of the row above: adds the somatic factor | 42 | 82.4 (3.4) |
| One trait, answering style, somatic and cognitive-affective factors[b] | $L(a_i\theta + g_i u_{(i)} + D_{ik})$ | Our extension: adds both factors of the bifactor model | 47 | 95.2 (3.7) |
| *Presence vs frequency IRT models* | | | | |
| Hurdle | $C_{i1} = p_i$, $C_{ik} = p_i\, L(a_{1i}\theta_1 + d_{ik})$ for $k = 2, 3$; $p_i = L(a_{0i}\theta_0 + c_i)$ | Magnus and Liu [31]; Magnus [32] | 46 | 56.7 (3.1) |
| Hurdle, always-zero group* | all items 0 with probability $\pi$, otherwise the hurdle model | Our extension: adds the always-zero class of Wall et al. [45] | 47 | 60.5 (3.3) |
| Hurdle, somatic factor | hurdle, with $g_{0i}u_1$ added in $p_i$ and $g_{1i}u_1$ in the second part for items in $G$ | Our extension of the hurdle model | 54 | 81.1 (3.9) |
| Zero-inflated, two traits | $L(a_{0i}\theta_0 + c_i)\, L(a_{1i}\theta_1 + d_{ik})$, $k = 1, 2, 3$ | Magnus and Garnier-Villarreal [33] | 55 | 68.7 (3.3) |

*Shown in detail in the main text. [b]Best fitting of the eleven. $L(x) = 1/(1 + e^{-x})$. $X_i$: answer to item $i$, 0 to 3. Traits, factors and style ($\theta$, $u$, $v$) vary between people; slopes, loadings and intercepts ($a$, $g$, $c$, $d$) vary between items. $\theta$: severity; $\theta_0$, $\theta_1$: presence and frequency traits; $v$: answering style; $s$: its spread, one value for all items and people (when $v$ is low, a person favors the extreme answers); $u_1$, $u_2$: somatic and cognitive-affective factors; $u_{(i)}$: the factor of item $i$. $G$: sleep, energy, appetite, movement. $a$: slopes; $g_i$: loading, how strongly item $i$ responds to its factor, estimated separately for each item; $c$, $d$: intercepts, with $d_{i1} > d_{i2} > d_{i3}$; $s > 0$. Names in the item files: standard models, `a1` $= a$, `a2` and `a3` $= g$ (somatic, cognitive-affective), `d1` to `d3` $= d$; in the two-trait model `a1` and `a2` are the cognitive-affective and somatic slopes. Answering style: `slope` $= a$, `som` and `cog` $= g$, `int` $= d_{i1}$, `gap1` $= d_{i1} - d_{i2}$, `gap2` $= d_{i2} - d_{i3}$, $s = \sqrt{\texttt{COV\_22}}/2$. Presence vs frequency: `anyslope` $= a_0$, `anyint` $= c$, `oftslope` $= a_1$, `som0` and `som1` $= g_0$ and $g_1$; hurdle models, `oftint` $= d_{i2}$ and `gap1` $= d_{i2} - d_{i3}$; zero-inflated model, `oftint` $= d_{i1}$, `gap1` and `gap2` as for answering style; $\pi = L(\texttt{PI})$ of the second class. Gain, left-out: log-likelihood gain over the one-trait model per 1,000 people in survey cycles not used for fitting; its standard error (SE) allows for the strata and sampling units of the survey.

Table S3: Single and confirmed drops under each model (%).

| | False positives | | | Power | Entry score |
|---|---|---|---|---|---|
| Model | 5 points average | 8 points average / limit | Confirmed average / limit | 8 points 11 to 3 / 11 to 6 | a baseline largest found |
| One trait* | **11.7** | 2.4 / 2.9 | 1.5 / 1.8 | 56 / 24 | 4.7 |
| Two traits, somatic and cognitive-affective | **10.8** | 2.0 / 2.6 | 1.3 / 1.7 | 57 / 23 | 4.2 |
| One trait, somatic factor | **10.8** | 2.0 / 2.8 | 1.3 / 1.8 | 57 / 22 | 4.3 |
| One trait, somatic and cognitive-affective factors | **10.2** | 1.7 / 2.7 | 1.1 / 1.8 | 57 / 22 | 4.4 |
| One trait, answering style | **12.6** | 3.1 / **7.5** | 1.9 / 4.3 | 56 / 24 | **12.9** |
| One trait, answering style, somatic factor | **11.6** | 2.6 / **7.9** | 1.6 / 4.7 | 57 / 23 | **14.4** |
| One trait, answering style, somatic and cognitive-affective factors[b] | **10.9** | 2.3 / **8.6** | 1.4 / 4.9 | 57 / 22 | **14.7** |
| Hurdle | **12.8** | 3.1 / **7.8** | 1.9 / 4.5 | 56 / 24 | **13.1** |
| Hurdle, always-zero group* | **13.5** | 3.5 / **8.1** | 2.1 / 4.6 | 56 / 24 | **13.0** |
| Hurdle, somatic factor | **12.0** | 2.7 / **8.3** | 1.7 / 4.8 | 56 / 23 | **15.7** |
| Zero-inflated, two traits | **13.3** | 3.3 / **8.1** | 2.0 / 4.5 | 56 / 24 | **10.1** |

Average: people with an expected score of 10 or more in whom nothing changes. Limit: certified upper bound, rounded up, over the central 99% of adults (outside the always-zero group where there is one). Confirmed: both of two follow-up scores at least 5 points below the average of two new baselines. Power: average chance that the drop is met when the expected score falls from 11 to 3 / from 11 to 6. Entry score a baseline: largest rate found for the confirmed 5-point drop when the score that qualified the person is one of the two baselines, among people whose chance of scoring 10 or more is at least 10%. *The two models shown in detail. [b]Best fitting of the eleven. False-positive rates above 5% are bold.

a 5-point rate of at most 12.0% to 18.0%, depending on the model. Rates averaged over all adults are low because most adults have expected scores near 0, from which a large drop is impossible. A rule that counts a single change of the same size in either direction has twice the rate shown.

### S4 The confirmed 5-point drop

Let $B_1, B_2$ be two baseline scores and $F_1, F_2$ two follow-up scores. The confirmed 5-point drop is met when $\max(F_1, F_2) \leq (B_1 + B_2)/2 - 5$. For a person in whom nothing changes, the four scores are independent draws from that person's score distribution, and the rate is

$$\sum_t \mathbb{P}(B_1 + B_2 = t)\, \mathbb{P}\left(S \leq \frac{t}{2} - 5\right)^2. \tag{S1}$$

The confirmed 50% drop is met when $\max(F_1, F_2) \leq (B_1 + B_2)/4$, half the average baseline; an average baseline of 0 never counts as a response. Limits for the 50% rule in Figure 3 and Table S4 cover people with expected scores of 10 or more only. Rates are higher below 10, because half of a low baseline is only a few points.

For 95% of people with an expected score of 10 or more, the rate of the confirmed 5-point drop was at most 1.6% to 3.6%, depending on the model. In the central 99.9% of adults, the limit stayed within 5% in ten models; under the best-fitting of the eleven, one person reached 5.2%. To calculate detection, each person kept the same style of answering and mix of symptoms while severity was lowered until the expected score had fallen from about 11 to about 3 or 6; in models with separate presence and frequency traits, both were lowered by the same amount.

*Averages instead of two confirmations.* With the same four questionnaires, a 6-point difference between the average of two baselines and the average of two follow-ups detected 84% to 86% of falls from 11 to 3 in the four standard models and 84% to 86% in the seven answering style and

Table S4: Seven measuring plans at expected scores of 10 or more. A: false positives and power, lowest to highest over eleven models. B: average false-positive rate / limit (%) under each model for the plans not in Figure 3 or Table S3.

**A. Every plan, range over eleven models**

| | Added | False positives | | Power for a true fall | | |
|---|---|---|---|---|---|---|
| Plan | weeks | average | limit | 11 to 3 | 20 to 10 | 11 to 6 |
| *Drop of at least 5 points* | | | | | | |
| One baseline, one follow-up | 0 | 10.2%–13.5% | 12.3%–20.7% | 86%–88% | 91%–94% | 56% |
| One baseline, both of two follow-ups | 2 | 3.4%–5.0% | 4.5%–9.4% | 78%–82% | 84%–90% | 41%–42% |
| Two baselines, one follow-up | 2 | 6.1%–9.0% | 7.9%–16.0% | 89%–91% | 92%–96% | 54%–55% |
| Two baselines, average of two follow-ups | 4 | 2.9%–5.1% | 4.2%–11.0% | 92%–94% | 96%–98% | 54%–55% |
| Two baselines, both of two follow-ups (confirmed) | 4 | 1.1%–2.1% | 1.7%–4.9% | 81%–85% | 86%–92% | 36%–37% |
| *Drop of at least 50%* | | | | | | |
| One baseline, one follow-up | 0 | 1.5%–3.0% | 4.4%–13.8% | 88%–91% | 54%–55% | 47%–48% |
| Two baselines, both of two follow-ups | 4 | 0.04%–0.15% | 0.20%–2.0% | 80%–85% | 29%–30% | 23%–24% |

**B. Average / limit (%) under each model**

| | Drop of at least 5 points | | | Drop of at least 50% | |
|---|---|---|---|---|---|
| Model | One baseline, both of two follow-ups | Two baselines, one follow-up | Two baselines, average of two follow-ups | One baseline, one follow-up | Two baselines, both of two follow-ups |
| One trait* | 4.2 / 4.7 | **7.4** / **8.3** | 3.8 / 4.5 | 2.0 / 4.8 | 0.06 / 0.24 |
| Two traits, somatic and cognitive-affective | 3.7 / 4.5 | **6.6** / **7.9** | 3.3 / 4.2 | 1.7 / 4.4 | 0.05 / 0.20 |
| One trait, somatic factor | 3.8 / 4.7 | **6.6** / **8.2** | 3.3 / 4.4 | 1.7 / 4.5 | 0.04 / 0.21 |
| One trait, somatic and cognitive-affective factors | 3.4 / 4.7 | **6.1** / **8.1** | 2.9 / 4.3 | 1.5 / 4.5 | 0.04 / 0.21 |
| One trait, answering style | 4.5 / **8.5** | **8.3** / **14.7** | 4.6 / **9.8** | 2.5 / **11.9** | 0.12 / 1.5 |
| One trait, answering style, somatic factor | 4.1 / **8.9** | **7.5** / **15.3** | 4.0 / **10.4** | 2.0 / **12.7** | 0.09 / 1.7 |
| One trait, answering style, somatic and cognitive-affective factors[b] | 3.8 / **9.4** | **6.9** / **16.0** | 3.6 / **11.0** | 1.8 / **13.3** | 0.07 / 2.0 |
| Hurdle | 4.7 / **8.7** | **8.5** / **15.0** | 4.7 / **10.2** | 2.6 / **12.6** | 0.12 / 1.7 |
| Hurdle, always-zero group* | 5.0 / **8.9** | **9.0** / **15.2** | **5.1** / **10.4** | 3.0 / **12.9** | 0.15 / 1.7 |
| Hurdle, somatic factor | 4.3 / **9.3** | **7.7** / **15.6** | 4.2 / **10.7** | 2.2 / **13.8** | 0.09 / 2.0 |
| Zero-inflated, two traits | 4.9 / **8.9** | **8.8** / **15.1** | 4.9 / **10.4** | 2.7 / **12.3** | 0.12 / 1.6 |

Two baselines are averaged. Added weeks: the least time beyond the shortest plan when paired scores are two weeks apart. Power: the average chance that the rule is met when the expected score truly falls as stated. A fall from 20 to 10 is exactly half, and one from 11 to 6 exactly 5 points, so chance decides whether the rule is met. Average: people with an expected score of 10 or more in whom nothing changes. Limit: certified upper bound, rounded up, for people with an expected score of 10 or more in the central 99% of adults. *The two models shown in detail. [b]Best fitting of the eleven. Values above 5% are bold in B.

Table S5: Largest false-positive rate found / certified limit (%) in other samples and ranges of people.

| | Models | 5 points | 8 points | 10 points | Confirmed |
| --- | --- | --- | --- | --- | --- |
| Interview, 2005–2018 | 11 | **20.5** / **20.8** | **8.4** / **8.7** | 4.0 / 4.3 | 4.8 / 5.0 |
| Self-administered, 2021–2023: nine models | 9 | **19.3** / **19.4** | **7.3** / **7.4** | 3.1 / 3.2 | 4.2 / 4.3 |
| bifactor model, slopes and loadings capped | 1 | **11.2** / **11.3** | 2.1 / 2.2 | 0.46 / 0.52 | 1.3 / 1.4 |
| best-fitting model, slopes and loadings capped | 1 | **19.3** / **19.6** | **7.3** / **7.6** | 3.2 / 3.5 | 4.3 / 4.4 |
| Weights adjusted for missing answers | 11 | **20.4** / **20.7** | **8.3** / **8.6** | 3.9 / 4.2 | 4.8 / 4.9 |
| Each trait within its own central 99% | 11 | **19.8** / **19.9** | **7.7** / **7.9** | 3.4 / 3.7 | 4.4 / 4.8 |
| Expected score 20 or more | 11 | **17.3** / **17.8** | **5.7** / **6.0** | 2.2 / 2.3 | – |

Each cell: the highest value over the models. The limit lies above the largest rate found by the distance in Section S9. Single drops: everyone in the range. Confirmed: people with an expected score of 10 or more. Expected score 20 or more: people in the central 99% whose expected score rounds to 20 or more. Models: number with a limit. Capped: slopes at most 3 and loadings between $-2$ and 2; in this smaller sample, the likelihood of these two models kept rising as one loading grew, so no finite maximum-likelihood estimate was found. –: not calculated. Values above 5% are bold.

Table S6: False-positive rates (%) at every expected score, average / limit, under two of the eleven models: the simplest, and the easiest to interpret of those with higher limits. Results for all eleven are in the repository.

| | One-trait model | | | | Hurdle model | | | |
| --- | --- | --- | --- | --- | --- | --- | --- | --- |
| Expected score | Share of adults | Smallest drop counted (points) | | | Share of adults | Smallest drop counted (points) | | |
| | | 5 | 8 | 10 | | 5 | 8 | 10 |
| 1 | 25.1 | 0.36 / 0.87 | <0.01 / 0.02 | 0.00 / 0.01 | 22.1 | 0.18 / 3.5 | <0.01 / 0.15 | 0.00 / 0.01 |
| 2 | 14.2 | 1.5 / 2.4 | 0.04 / 0.09 | <0.01 / 0.01 | 14.6 | 1.1 / **7.3** | 0.03 / 0.73 | <0.01 / 0.08 |
| 3 | 9.1 | 3.1 / 4.0 | 0.15 / 0.24 | 0.01 / 0.03 | 9.5 | 2.7 / **10.4** | 0.14 / 1.7 | 0.01 / 0.28 |
| 4 | 6.4 | 4.7 / **5.6** | 0.34 / 0.46 | 0.04 / 0.06 | 6.8 | 4.3 / **12.8** | 0.36 / 2.9 | 0.05 / 0.64 |
| 5 | 4.8 | **6.2** / **7.0** | 0.58 / 0.74 | 0.08 / 0.11 | 5.2 | **5.8** / **14.8** | 0.67 / 4.1 | 0.12 / 1.2 |
| 6 | 3.8 | **7.5** / **8.2** | 0.87 / 1.1 | 0.14 / 0.18 | 4.1 | **7.1** / **16.4** | 1.0 / **5.1** | 0.22 / 1.7 |
| 7 | 3.0 | **8.6** / **9.2** | 1.2 / 1.4 | 0.21 / 0.26 | 3.2 | **8.3** / **17.7** | 1.4 / **6.1** | 0.34 / 2.2 |
| 8 | 2.4 | **9.5** / **10.0** | 1.5 / 1.7 | 0.29 / 0.34 | 2.5 | **9.6** / **18.7** | 1.9 / **6.8** | 0.50 / 2.7 |
| 9 | 1.9 | **10.4** / **10.8** | 1.8 / 2.0 | 0.38 / 0.44 | 1.9 | **10.9** / **19.5** | 2.3 / **7.4** | 0.67 / 3.0 |
| 10 | 1.5 | **11.1** / **11.5** | 2.1 / 2.2 | 0.48 / 0.53 | 1.5 | **12.0** / **19.9** | 2.8 / **7.8** | 0.85 / 3.3 |
| 11 | 1.2 | **11.7** / **12.0** | 2.3 / 2.5 | 0.57 / 0.62 | 1.2 | **13.0** / **20.1** | 3.2 / **8.0** | 1.0 / 3.5 |
| 12 | 1.00 | **12.1** / **12.4** | 2.5 / 2.7 | 0.65 / 0.69 | 0.98 | **13.7** / **20.1** | 3.6 / **8.1** | 1.2 / 3.5 |
| 13 | 0.80 | **12.5** / **12.7** | 2.7 / 2.8 | 0.71 / 0.74 | 0.79 | **14.2** / **20.1** | 3.8 / **8.1** | 1.3 / 3.5 |
| 14 | 0.65 | **12.7** / **12.8** | 2.8 / 2.9 | 0.75 / 0.76 | 0.64 | **14.5** / **20.1** | 4.0 / **8.0** | 1.3 / 3.5 |
| 15 | 0.53 | **12.7** / **12.8** | 2.8 / 2.9 | 0.76 / 0.76 | 0.53 | **14.6** / **19.8** | 4.0 / **7.7** | 1.4 / 3.3 |
| 16 | 0.44 | **12.6** / **12.8** | 2.8 / 2.9 | 0.74 / 0.76 | 0.43 | **14.5** / **19.3** | 4.0 / **7.3** | 1.3 / 3.1 |
| 17 | 0.36 | **12.4** / **12.6** | 2.6 / 2.8 | 0.69 / 0.72 | 0.34 | **14.3** / **18.6** | 3.8 / **6.8** | 1.3 / 2.8 |
| 18 | 0.29 | **11.9** / **12.2** | 2.4 / 2.6 | 0.61 / 0.66 | 0.28 | **13.9** / **17.9** | 3.6 / **6.2** | 1.1 / 2.4 |
| 19 | 0.24 | **11.4** / **11.7** | 2.2 / 2.4 | 0.52 / 0.57 | 0.22 | **13.4** / **17.0** | 3.3 / **5.5** | 1.0 / 2.1 |
| 20 | 0.19 | **10.6** / **11.0** | 1.8 / 2.1 | 0.40 / 0.47 | 0.16 | **12.6** / **15.9** | 2.9 / 4.8 | 0.82 / 1.7 |
| 21 | 0.15 | **9.6** / – | 1.5 / – | 0.29 / – | 0.12 | **11.6** / **14.7** | 2.4 / 4.0 | 0.63 / 1.3 |
| 22 | 0.11 | **8.3** / – | 1.1 / – | 0.18 / – | 0.09 | **10.3** / **13.2** | 1.9 / 3.2 | 0.44 / 0.90 |
| 23 | 0.08 | **6.8** / – | 0.68 / – | 0.10 / – | 0.06 | **8.6** / **11.0** | 1.3 / 2.1 | 0.26 / 0.51 |
| 24 | 0.06 | 4.9 / – | 0.35 / – | 0.04 / – | 0.03 | **6.6** / – | 0.75 / – | 0.12 / – |
| 25 | 0.03 | 2.9 / – | 0.13 / – | 0.01 / – | 0.02 | 4.1 / – | 0.32 / – | 0.04 / – |
| 26 | 0.01 | 1.0 / – | 0.02 / – | <0.01 / – | <0.01 | – | – | – |

Expected score: the score a person would average over many repeated administrations, rounded (row 10 holds 9.5 to 10.5). Average: adults with that expected score. Limit: certified, rounded up, over the central 99% of adults; –: none found in that range, or too few people to average. Values above 5% are bold.

presence vs frequency models. Its limit was 1.8% to 2.0% in the four, close to that of the confirmed 5-point drop (1.7% to 1.8%), but 5.9% to 6.9% in the seven, against 4.3% to 4.9% for the confirmed 5-point drop.

*Severity that fluctuates.* If severity itself shifts between baseline and follow-up around an unchanged level, some counted drops reflect real, temporary shifts and are not false positives. With random shifts (standard deviation 0.1, 0.2 or 0.3 of US adult severity, shared by the two scores of a period), the confirmed 5-point drop was counted 1.9% to 3.1%, 4.6% to 6.6% and 8.8% to 11.3% of the time on average, and a single 8-point drop 2.3% to 4.1%, 4.0% to 6.4% and 6.8% to 9.7%. Confirmation therefore does not protect against real fluctuation. These ranges cover all eleven models, and a shift means nearly the same in each: it moves severity, and where a model has two traits for mood and body symptoms, or for presence and frequency, it moves both by the same amount; answering style and symptom factors stay as they are. Among people with an expected score of 10 or more, a shift with standard deviation 0.3 changed the expected score by 2.6 to 3.1 points (standard deviation), depending on the model.

*A symptom mix that changes.* If the mix of symptoms changes between visits while severity does not, something about the person has changed, so drops counted then are not false positives either. As an extreme case, we drew the mix anew at each visit in the six models in which some traits act on only some of the items. Among people with an expected score of 10 or more, the average chance that the rule is met when the symptom mix changes and severity does not was 14.8% to 17.6% for a 5-point drop in the five models with symptom factors on top of severity, and 10.8% in the model with two correlated factors, where the expected score was held fixed. For a 10-point drop, the largest chance found for any person in the central 99% was 6.3% under the best-fitting model and at most about 4.8% under the other five.

*Two baselines that differ widely.* In all eleven models with steady severity, two baselines differed by 7 points or more in 6.7% to 11.4% of people with an expected score of 10 or more. The false-positive rate of the confirmed 5-point drop was 1.2% to 2.0% at such a gap, about the same as at smaller gaps, and 0.69% to 1.4% when a third baseline was averaged in, a different plan whose limit was not calculated. These are averages over people; for one person, the rate can be higher at a wide gap. A wide gap was more common when severity fluctuated (19.6% to 25.9%).

### S5 Enrollment on a score of 10 or more

A limit for a new pair of scores is a chance before the baseline is seen. Once a baseline is known, the chance of a drop depends on it: under the one-trait model, a person with an expected score of about 6.3 has a 5-point rate of 7.8%, but after a baseline of 11 the chance of a follow-up of 6 or less is 56.7%. Entry on a high score is the common case.

When people enter because $S_1 \geq 10$ and $S_1$ is reused as baseline, the rate of a $c$-point drop for a person with traits $\theta$ is $q_c(\theta) = \mathbb{P}_\theta(S_1 - S_2 \geq c \mid S_1 \geq 10)$. The average among those enrolled weights each person by the chance of enrolling. A fresh baseline is a new score taken after entry. If it is independent of $S_1$ given the person's traits, each person's rate is the rate without selection, and only the mix of people changes (Table S7).

With a reused entry score, no limit below 100% holds for everyone. For $c \leq 10$, a person who enrolled and then scores 0 has met the rule, so $q_c(\theta) \geq \mathbb{P}_\theta(S_2 = 0)$, which approaches 1 as severity falls. The limit for a 5-point drop therefore depends on who is counted: across eleven models it was 20.1% to 37.2% among people in the central 99% with at least a 50% chance of enrolling, and 46.7% to 69.7% among those with at least a 10% chance. For a drop of at least 50% from a fresh baseline, the certified limit was 10.7% to 26.2% among people in the central 99% with at least a

Table S7: Average false-positive rates (%) among adults enrolled at a PHQ-9 of 10 or more.

| Smallest | One-trait model | | Hurdle model | | Lowest to highest, eleven models | |
|---|---|---|---|---|---|---|
| drop (points) | Reused | Fresh | Reused | Fresh | Reused | Fresh |
| 5 | **20.0** | **11.0** | **21.9** | **12.4** | **17.1** to **21.9** | **9.6** to **12.4** |
| 6 | **12.9** | **6.8** | **14.8** | **8.1** | **10.5** to **14.8** | **5.6** to **8.1** |
| 7 | **7.7** | 3.9 | **9.4** | **5.0** | **5.8** to **9.4** | 3.0 to **5.0** |
| 8 | 4.2 | 2.1 | **5.6** | 3.0 | 2.9 to **5.6** | 1.5 to 3.0 |
| 9 | 2.0 | 1.1 | 3.1 | 1.7 | 1.3 to 3.1 | 0.73 to 1.7 |
| 10 | 0.92 | 0.52 | 1.7 | 0.94 | 0.54 to 1.7 | 0.32 to 0.94 |
| 11 | 0.38 | 0.23 | 0.84 | 0.50 | 0.21 to 0.84 | 0.13 to 0.50 |
| 12 | 0.15 | 0.10 | 0.41 | 0.25 | 0.08 to 0.41 | 0.05 to 0.25 |
| 50% of baseline | **9.0** | 3.9 | **10.2** | 4.9 | **7.2** to **10.2** | 2.9 to 4.9 |

Reused: the score that qualified the person is the baseline. Fresh: a new score after entry is the baseline. 50% of baseline: the follow-up score is at most half the baseline score, which must be above 0. Hurdle model: with an always-zero group. Values above 5% are bold.

10% chance.

A fresh baseline taken soon after entry may not be independent of the entry score, because the PHQ-9 asks about the last two weeks and the periods can overlap. If repeated scores of one person are correlated in this way, a second measurement does not fully remove regression to the mean [49]. We let the two scores be correlated given the person's traits, with correlation 0.5 or 0.7 between the normal variables of a Gaussian copula, which are cut at the quantiles of the score distribution (the correlation of the scores themselves is slightly lower; copulas for discrete scores are reviewed in [52]) and searched for the largest 8-point rate among people in the central 99% with at least a 10% chance of enrolling. In the four standard models it rose from 2.6%–2.8% with an independent baseline to 3.7%–4.3% and 5.5%–6.3%; in the other seven, from 7.4%–8.3% to 11.0%–16.6% and 15.6%–23.3%.

The limit of the confirmed 5-point drop assumes the same independence. We repeated the calculation with the same copula correlations, 0.5 or 0.7, between the entry score and either the first new baseline only, as may happen when the baselines are taken two and four weeks after entry, or both new baselines (which then also had that correlation with each other). Follow-ups stayed independent. With only the first new baseline correlated, the average rate among enrolled adults rose from 1.0%–1.8% to 1.4%–2.4% (correlation 0.5) or 1.5%–2.6% (0.7) across eleven models. The largest rate found among people in the central 99% with at least a 10% chance of enrolling stayed within 5% in the four standard models (2.0%–2.3% or 2.8%–3.1%) but not in the other seven, where it rose from 4.3%–4.8% to 5.6%–8.2% or 6.7%–10.7%. With both correlated, averages were 2.9%–4.5% or 4.0%–5.9%, and the largest rate exceeded 5% in every model: 6.5%–7.1% or 11.0%–11.9% in the four standard models and 12.5%–18.0% or 19.5%–27.1% in the other seven. The limit within 5% for the confirmed 5-point drop therefore holds for new baselines that are independent of the entry score given the person's traits. How strongly such scores are correlated cannot be learned from one visit.

### S6 Intervals for one score, and minimal detectable change

*Three 95% intervals for one score.* Each kind assigns an interval to each of the 28 scores $s = 0, \ldots, 27$. The usual interval is $s \pm 1.96\,\mathrm{SD}\sqrt{1-\alpha}$, with the SD and Cronbach's alpha ($\alpha = 0.84$) of our sample, cut off at 0 and 27; its half-width is 3.2 points. The other two are built from the one-trait model, in which a person of severity $\theta$ has expected score $\mu(\theta)$. The model-based interval runs from $\mu(m_s - 1.96\,\sigma_s)$ to $\mu(m_s + 1.96\,\sigma_s)$, where $m_s$ and $\sigma_s$ are the mean and standard deviation of severity among adults who score $s$. The exact interval [15] runs from $\mu(\theta_L)$ to $\mu(\theta_U)$, where $\mathbb{P}_{\theta_L}(S \geq s) = 2.5\%$ and $\mathbb{P}_{\theta_U}(S \leq s) = 2.5\%$; it starts at 0 for $s = 0$ and ends at 27 for $s = 27$. Under the one-trait model it covers each person's expected score at least 95% of the time.

*Coverage.* A person with traits $\theta$ under any of the eleven models has expected score $e(\theta) = \sum_s s\,\mathbb{P}_\theta(S = s)$ and coverage $\sum_s \mathbb{P}_\theta(S = s)$, summed over the scores whose interval contains $e(\theta)$. We calculated both exactly for each of 2,097,152 people drawn from each model, and averaged the coverage in steps of 0.1 point of expected score (Figure 1). Averaged over all adults, coverage was 94.2% to 95.4% for the usual interval, 82.1% to 95.2% for the model-based one, and 98.0% to 98.6% for the exact one. The model-based interval for a score of 0 starts at 0.04, so it never covers an adult who always scores 0; this gives the lowest of its averages, under the hurdle model with an always-zero group. Under the seven answering style and presence vs frequency models, the exact interval's average coverage at one expected score was as low as 92.4% to 94.3%, and 5% of people with expected scores of 10 or more had a coverage of at most 90.1% to 92.4%. All these percentages are rounded down.

*Intervals and change rules.* Both use the distribution of one person's scores at fixed traits. An interval uses it to find the severities that are compatible with one score; a false-positive rate is the chance that two such scores differ by at least the threshold. The change rules are therefore not derived from the intervals.

*Minimal detectable change.* The usual formula is $\mathrm{MDC}_{95} = 1.96\sqrt{2}\,\mathrm{SD}\sqrt{1 - \text{reliability}}$, with one error variance for everyone. We replaced it by $1.96\sqrt{2V(e)}$, where $V(e)$ is the variance of repeated scores for one person, averaged over people with expected score $e$. These are the lines of Figure 4; the band uses each person's own variance. The 95% is nominal, because the formula treats errors as normal; PHQ-9 scores are whole numbers, so the actual chance of a larger change can differ.

Two published values use one error for everyone. Löwe et al. multiplied the standard error of one score, 2.44 points in their less reliable retest sample, by 1.96, obtained 4.78 points, and concluded that a change of 5 or more points is true change “with 95% certainty” [5]. That standard error describes a single score, whereas a change involves the errors of two. For the difference between two scores, the formula above gives $1.96\sqrt{2} \times 2.44 = 6.76$ points. McAleavey's table of PHQ-9 differences [10] divides a 5-point difference by a standard error of 2.65 points, which gives 1.887. With normal errors, the chance of a drop at least that large without change is $1 - \Phi(1.887) = 3.0\%$. The 6.76 points and the 3.0% are our calculations, not the authors'.

#### S7 What one visit cannot show

All rates assume that a model of how scores differ between people also describes how one person's scores vary [34, 35]. Two calculations show what depends on this.

*Stable item-by-item habits*, such as always reporting poor sleep, make repeated scores agree more [10]. We gave each person a stable effect on each item (in the presence vs frequency models, separate effects on whether a symptom is reported and how often), chosen so that the answer probabilities at one visit stay exactly those of the model. One visit therefore cannot detect such habits. We let them make up 10%, 25% or 50% of the chance variation of each answer, on the logistic scale, in all eleven models (Table S8).

Averages fell, much as single-testing estimates tend to understate how consistently people are classified when a person's two results are positively correlated [53]. The least favorable person fared worse. Taking the largest over the three shares, the highest rate found for the confirmed 5-point drop rose from 4.4%–4.7% without habits to 6.5% in the four presence vs frequency models, and from 4.3%–4.8% to 5.7% in the three answering style models; in the four standard models it stayed at 2.0% or less. The largest of all, about 6.5%, was found under the hurdle model with an always-zero group at 50%. The central 99% here covers traits and habits together, so its most extreme traits lie further out than in the central 99% of traits alone. That gives most of the rise in the answering style models, where people with traits that far out reached 5.0%–5.5% without habits; in the presence vs frequency models they reached only 4.5%–4.7%, so there the rise comes from the habits. When traits and habits were each kept within their own central 99%, the largest of all was the same. A single 10-point drop reached 6.2% and a single 5-point drop 24.0%. Such rates belong to people with an unusual combination of traits and habits: for 99% of people with an expected score of 10 or more, the confirmed 5-point drop's rate was at most about 4.0%, and averaged over habits its highest rate at any one set of traits was 4.3%. A second program, written separately in R, confirmed these highest rates. They were found by search and are not certified. A limit of 5% for the confirmed 5-point drop, or for a single 10-point drop, therefore assumes that people have no stable habits in answering particular items.

The same question can be asked without any response model. Among all people whose nine answers are independent within a visit and between visits, whatever their item probabilities, the highest rate found was 24.0% for a 5-point drop, 6.2% for 10 points, 4.8% for 11 points and 6.8% for the confirmed 5-point drop (highest found by search, not certified). For 5 and 11 points, this is the rate of a person who answers 0 or 3 to every item with equal chance. These people include everyone in Table S8, whose highest rate for the confirmed 5-point drop, about 6.5%, is therefore lower. The search leaves out answers that depend on each other within a visit.

Conversely, one visit cannot tell habits from the traits of the other models, so the higher limits of the answering style and presence vs frequency models may overstate the error of people whose answers are stable.

*Agreement between visits.* The models imply a correlation of 0.85 to 0.88 between two scores of the same US adults when nothing changes. In the PHQ-9 validation study, in which 580 US primary care patients completed the form in the clinic and were interviewed by telephone within 48 hours, it was 0.84 [1], below our models' range. Scores that agree less than the models imply would fit some fluctuation in severity (Supplementary Section S4), but the change from form to interview may also explain the difference. In three studies that repeated the PHQ-9 after one or two weeks, the retest correlation (intraclass in one) ranged from 0.74 to 0.98 [54–56], but such studies are few and small and differ widely, and because their values lie on both sides of our models' range they neither support nor rule out the assumption about one person's repeated scores, whose limit a correlation in a group cannot test. In 60 patients on methadone treatment who repeated the PHQ-9 after four to six weeks of watchful waiting, the intraclass correlation was 0.78 and about 20% improved by 7 points or more [57]; all were in treatment and 37% took antidepressants, so true change is mixed in, and this share is not a false-positive rate and does not test our models. The question is not settled: repeated scores collected in the same way from stable patients are needed.

### S8 Proofs

**Lemma 1** (Upper bound over a range of people)**.** *Let the nine items be independent given the traits, and all questionnaires independent of each other given the traits. Let $R$ be a box of trait values. For each item $i$ and $k = 1, 2, 3$ let $\underline{p}_{ik} \leq \mathbb{P}_\theta(X_i \geq k) \leq \bar{p}_{ik}$ for every $\theta \in R$, with $\underline{p}_{ik}$ and $\bar{p}_{ik}$ nonincreasing in $k$. Let $\bar{S}$ and $\underline{S}$ be sums of nine independent item scores with these upper and lower tail probabilities. Consider a rule that, once met, stays met if any baseline score is higher or*

Table S8: Stable answering habits: false-positive rates (%) when a share of the chance variation of each answer is a lasting habit of the person.

| Model and | 5 points | | 10 points | Confirmed 5-point drop | | | |
|---|---|---|---|---|---|---|---|
| habit share | Average | Highest | Highest | Average | Over habits | 99% at most | Highest |
| One trait* | | | | | | | |
| 0% | **11.7** | **12.7** | 0.76 | 1.5 | 1.7 | 1.7 | 1.7 |
| 10% | **10.6** | **13.4** | 0.90 | 1.2 | 1.4 | 1.7 | 2.0 |
| 25% | **8.9** | **12.5** | 0.71 | 0.86 | 1.00 | 1.3 | 1.7 |
| 50% | **5.6** | **10.7** | 0.39 | 0.34 | 0.41 | 0.74 | 1.2 |
| Two traits, somatic and cognitive-affective | | | | | | | |
| 0% | **10.8** | **12.3** | 0.67 | 1.3 | 1.6 | 1.6 | 1.6 |
| 10% | **9.8** | **13.0** | 0.81 | 1.0 | 1.3 | 1.5 | 1.8 |
| 25% | **8.1** | **12.1** | 0.63 | 0.71 | 0.92 | 1.2 | 1.6 |
| 50% | **5.0** | **10.3** | 0.34 | 0.28 | 0.37 | 0.65 | 1.1 |
| One trait, somatic factor | | | | | | | |
| 0% | **10.8** | **12.6** | 0.72 | 1.3 | 1.7 | 1.7 | 1.7 |
| 10% | **9.7** | **13.0** | 0.80 | 1.0 | 1.4 | 1.5 | 1.8 |
| 25% | **8.1** | **12.1** | 0.62 | 0.71 | 0.97 | 1.2 | 1.6 |
| 50% | **5.0** | **10.2** | 0.33 | 0.28 | 0.39 | 0.65 | 1.1 |
| One trait, somatic and cognitive-affective factors | | | | | | | |
| 0% | **10.2** | **12.4** | 0.68 | 1.1 | 1.7 | 1.6 | 1.7 |
| 10% | **9.1** | **12.6** | 0.72 | 0.92 | 1.3 | 1.4 | 1.7 |
| 25% | **7.5** | **11.7** | 0.56 | 0.62 | 0.92 | 1.1 | 1.5 |
| 50% | 4.6 | **9.9** | 0.30 | 0.23 | 0.36 | 0.57 | 1.0 |
| One trait, answering style | | | | | | | |
| 0% | **12.6** | **19.4** | 3.3 | 1.9 | 4.3 | 4.0 | 4.3 |
| 10% | **11.5** | **21.8** | 4.8 | 1.6 | 3.8 | 3.6 | **5.5** |
| 25% | **9.8** | **22.2** | **5.1** | 1.1 | 3.1 | 3.1 | **5.7** |
| 50% | **6.6** | **22.2** | **5.1** | 0.55 | 1.9 | 2.1 | **5.7** |
| One trait, answering style, somatic factor | | | | | | | |
| 0% | **11.6** | **19.8** | 3.5 | 1.6 | 4.5 | 3.8 | 4.5 |
| 10% | **10.6** | **21.9** | 4.9 | 1.3 | 4.0 | 3.4 | **5.6** |
| 25% | **8.9** | **22.3** | **5.2** | 0.98 | 3.3 | 2.9 | **5.7** |
| 50% | **5.9** | **22.2** | **5.2** | 0.45 | 2.0 | 1.9 | **5.7** |
| One trait, answering style, somatic and cognitive-affective factors[b] | | | | | | | |
| 0% | **10.9** | **20.4** | 3.9 | 1.4 | 4.8 | 3.6 | 4.8 |
| 10% | **9.9** | **22.0** | 4.9 | 1.2 | 4.3 | 3.2 | **5.6** |
| 25% | **8.3** | **22.2** | **5.2** | 0.84 | 3.5 | 2.7 | **5.7** |
| 50% | **5.4** | **22.1** | **5.1** | 0.38 | 2.2 | 1.7 | **5.6** |
| Hurdle | | | | | | | |
| 0% | **12.8** | **19.8** | 3.3 | 1.9 | 4.4 | 4.1 | 4.4 |
| 10% | **12.0** | **23.0** | **5.3** | 1.7 | 4.0 | 3.8 | **5.9** |
| 25% | **10.8** | **23.9** | **6.0** | 1.3 | 3.4 | 3.6 | **6.4** |
| 50% | **8.2** | **24.0** | **6.2** | 0.82 | 2.4 | 3.0 | **6.5** |
| Hurdle, always-zero group* | | | | | | | |
| 0% | **13.5** | **20.1** | 3.4 | 2.1 | 4.5 | 4.2 | 4.5 |
| 10% | **12.7** | **23.2** | **5.4** | 1.8 | 4.1 | 4.0 | **6.0** |
| 25% | **11.4** | **24.0** | **6.0** | 1.5 | 3.5 | 3.7 | **6.4** |
| 50% | **8.8** | **24.0** | **6.2** | 0.93 | 2.4 | 3.1 | **6.5** |
| Hurdle, somatic factor | | | | | | | |
| 0% | **12.0** | **20.3** | 3.5 | 1.7 | 4.7 | 3.8 | 4.7 |
| 10% | **11.2** | **23.3** | **5.5** | 1.5 | 4.3 | 3.6 | **6.1** |
| 25% | **10.0** | **24.0** | **6.0** | 1.2 | 3.6 | 3.3 | **6.4** |
| 50% | **7.5** | **24.0** | **6.2** | 0.70 | 2.5 | 2.7 | **6.5** |
| Zero-inflated, two traits | | | | | | | |
| 0% | **13.3** | **20.1** | 3.3 | 2.0 | 4.5 | 4.1 | 4.5 |
| 10% | **12.4** | **23.2** | **5.4** | 1.8 | 4.1 | 4.0 | **6.0** |
| 25% | **11.1** | **24.0** | **6.0** | 1.4 | 3.5 | 3.6 | **6.4** |
| 50% | **8.5** | **24.0** | **6.2** | 0.86 | 2.4 | 3.0 | **6.5** |

Average: people whose expected score, averaged over habits, is 10 or more. Highest: largest rate found by search for one person among the central 99% of traits and habits together; not a certified limit. Over habits: largest rate found at one set of traits in the central 99%, averaged over habits. 99% at most: rate that 99% of people whose own expected score, habits included, is 10 or more do not exceed. *The two models shown in detail. [b]Best fitting of the eleven. Values above 5% are bold.

*any follow-up score is lower. For every person with $\theta \in R$ in whom nothing changes, the chance of meeting the rule is at most its chance when the baseline scores are copies of $\bar{S}$ and the follow-up scores are copies of $\underline{S}$, all independent of each other.*

*Proof.* For $\theta \in R$, each item score lies stochastically between the item scores with tails $\underline{p}_{ik}$ and $\bar{p}_{ik}$. The items are independent given $\theta$, so $\underline{S}$, $S$ and $\bar{S}$ can be built on one probability space with $\underline{S} \leq S \leq \bar{S}$. Do this independently for each questionnaire. Replacing every baseline score by its $\bar{S}$ and every follow-up score by its $\underline{S}$ can then only turn a rule that is not met into one that is met. □

All rules with new baselines whose limits we certify have this property. For a single $c$-point drop the bound is $\sum_s \mathbb{P}(\bar{S} = s)\,\mathbb{P}(\underline{S} \leq s - c)$; for the confirmed 5-point drop it is expression (S1) with $\bar{S}$ for the baselines and $\underline{S}$ for the follow-ups. For a reused entry score, the same argument bounds the numerator of $q_c(\theta)$, and $\mathbb{P}(\underline{S} \geq 10)$ bounds its denominator from below over the same box; the bound is their ratio, or 1 if that is smaller.

#### S9 Computation and software

*Model fitting.* All eleven models were fitted in R 4.6.2 with `mirt` 1.46.1 [29] by marginal maximum likelihood with survey weights. The four standard models use the graded response items supplied with `mirt`. For the seven answering style and presence vs frequency models, we wrote the item formulas as custom items, and `mirt` estimated their values: a hurdle item, a two-trait zero-inflated item, and a graded response item with scaled thresholds. Where published code exists, our formulas gave the same answer probabilities. The always-zero group, which only the hurdle model shown in detail has, is a second class in `mirt`'s mixture model whose members score 0 on every item. Each model was fitted from at least five starts; in the seven with our own formulas, the starts used a coarser integration grid and the best was then refined on the final grid. Every stored solution is within 0.1 log-likelihood unit of the best value reached from any start, and a finer integration grid moved no item value by more than 0.002, in all eleven models. A separately written Python program fitted the same models as a check. Under its item values and those from R, averages and largest rates of the 5-, 8- and 10-point drops and the confirmed 5-point drop differed by at most 0.01 percentage points in every model.

*Averages and detection.* The distribution of the summed score at given traits was computed exactly [21]. Averages used simulated people from each fitted model ($2^{18}$ to $2^{21}$ people, depending on the analysis), except those with a changing symptom mix, which were calculated by numerical integration. Item values were treated as known, and the sampling error of the limits was not calculated.

*Certified limits.* Limits were calculated with the author's own software: the R package `proEXACT` 0.2.0 for the one-trait model and Python 3.13.2 programs for the others. This software is separate from the analysis code and is available to reviewers on request. The central 99% of adults holds the people whose traits have a squared Mahalanobis distance from the mean of at most the 99% point of the chi-square distribution, with one degree of freedom for each trait, style and factor of the model (1 to 4). In the hurdle model with an always-zero group, these are 99% of the adults outside that group. The region was covered by boxes, each bounded by Lemma 1. In every model, the chance of an answer of $k$ or higher rises or falls steadily with each trait, or is a product of two chances that do, so the lowest and highest values that the lemma needs come from corners of the box. The corner can differ between items and between values of $k$, so the bound usually belongs to no single person. Some limits cover only expected scores of 10 or more: those of the 50% drop, of the plans in Table S4, and of the confirmed 5-point drop in Table S5 and with the first threshold fixed. For these, a box is left out only if its largest expected score is below 10. The always-zero group never shows a drop and needs no bound. The boxes with the largest bounds were divided until the bound was close to the largest rate found by direct search (before rounding, within 0.3 percentage points in Table 1 and 0.6 in Table S5; other limits can lie further above). For a 5-point drop, the largest rates found were 12.3% to 20.4% across eleven models, against limits of 12.3% to 20.7%. The recursion and the bounds use ordinary floating-point arithmetic; printed limits are rounded up. A single drop one point smaller is not enough: the largest rate found was 5.04% to 6.12% for a 9-point drop in the seven models that need 10 points, and 7.75% to 8.16% for a 6-point drop in the four standard models.

*Verifying the limits.* The repository holds a separate program in R and C++ (`check_limits.R`) that takes the models and item values as given and verifies 44 limits: those of the 5-, 8- and 10-point drops in Table 1 and of the confirmed 5-point drop in Table S3, under all eleven models. It covers the central 99% with boxes and accepts a limit only if no box has a higher bound by Lemma 1. The program works in floating-point arithmetic and accepts a box only with a margin of $10^{-9}$, while the calculated bound on its rounding error is at most $8.4 \times 10^{-12}$ in every model, given standard double precision. It does not cover the other certified limits: other drop sizes, the 50% rule, the other plans, the refits, limits by expected score, and rules with a reused entry score.

*Checks.* A second program, written separately in R, recomputed under every model the averages, the detection of true falls, and the averages among enrolled adults, and searched for people above each limit of a single drop, of the plans in Table S4, of rules with a reused entry score, of the refits in Table S5, and of the answering style models with the first threshold fixed. It found none. A program in R also calculated the ends of the three intervals for one score and their coverage in Figure 1 again, with other random people, and agreed. A further, separately written program recalculated the results for the entry score as one of two baselines, for fluctuating severity and for two widely differing baselines with or without a third, and part of those for new baselines correlated with the entry score.

*Which models each result covers.* Results that do not cover all eleven models are listed in Table S9, with the reason.

Table S9: Which models each result covers.

| Result | Models | Reason it does not cover all eleven |
| --- | ---: | --- |
| The need for a 10-point drop | 7 | Rests on the answering style and presence vs frequency models; in the others 7 points are enough. |
| Answering style models with another threshold held fixed | 3 | Only these models have a choice of threshold. |
| Exclusion of adults who always score 0 | 1 | Only the hurdle model shown in detail has this group. |
| Item formulas written for this study | 7 | The other four use the items supplied with `mirt`. |
| Chance that a rule is met when the symptom mix changes and severity does not | 6 | In the other five, every trait acts on all nine items, so there is no mix of symptoms to change. |
| Limits in the self-administered cycle | 9 | The other two have a limit only with slopes and loadings capped, because one loading kept growing in the fit. |

*Outputs in the repository.* The repository with the analysis code (`https://github.com/measured-research/phq9-false-positive-rates`) holds the item values with standard errors, further fit statistics, and the full tables behind this appendix: every threshold from 4 to 12 points at every expected score, all repeated-questionnaire rules, and MDC95 with the rate of a 6-point change by expected score.

*Related software.* `easyRasch2` [20] tests one person's change under Rasch-family models, `mirt` computes a reliable change index, and `irtQ` [58] and `cacIRT` [59] estimate how accurately and consistently a cutoff classifies people. We did not find upper bounds on the false-positive rates of summed-score change rules under the graded response model in these tools.
